# Geographic scale and uncertainty in childhood blood lead surveillance in Bangladesh’s 2025 Multiple Indicator Cluster Survey

**DOI:** 10.64898/2026.12.18.26370928

**Authors:** Shorful Alam, Md Foysal Ahmed, Nazmul Haque, A T M Shariful Alam, Md Abu Kowser, Mohammad Omar Faroque, Mirza Nazmul Hasan

## Abstract

Bangladesh’s 2025 Multiple Indicator Cluster Survey (MICS) measured venous blood lead in children aged 12–59 months nationwide, and a same-survey analysis reported that higher household wealth goes with higher blood lead nationally but with lower blood lead among neighbours in the same survey cluster. In this cross-sectional secondary analysis we used that reversal as a benchmark to ask how the geographic scale of adjustment changes the wealth association, how blood lead distributions differ between high- and low-lead areas, and how stable a list of priority domains is. We analysed 10,622 children with valid results in 2,985 clusters and reproduced all 224 audited cells of the official prevalence table. Per household-population standard deviation (SD) of wealth, age- and sex-adjusted geometric-mean blood lead was 12.27% higher nationally (95% confidence interval (CI) 10.47 to 14.09) and 4.23% lower within clusters (95% CI 2.57 to 5.87 lower; 2.69% lower with maternal education added); it was 2.04% lower within the 67 reporting domains and 3.81% lower within upazilas (sub-districts). A spatial smooth of location (Spatial+) gave *−*0.55% with 20 basis functions and *−*4.01% to *−*4.09% with 300 to 400. Domain 10th, 50th, 90th and 95th percentiles of adjusted log blood lead rose in parallel with the mean (slopes 0.95 to 1.01): high-lead domains differed mainly by a shift of the whole distribution, not a heavier upper tail. Eight domains had at least a 0.90 model probability of being among the 15 priority domains, defined by the highest modelled prevalence of blood lead *≥*5 µg/dL, under all four weightings and three spatial structures; the number meeting it ranged from eight to ten, so membership at the margin depended on the analysis. Surveillance reports should state the geographic scale of each comparison and publish priority lists with their sensitivity to weights, spatial structure and sampling.

## 1 Introduction

Lead has no known safe level for children, and cognitive harm is detectable below 5 µg/dL (Lanphear et al., 2005). Modelling for 2019 attributed 5.545 million adult cardiovascular deaths and the loss of 765 million IQ points in children under five to lead exposure, mostly in low- and middle-income countries (Larsen and Sánchez-Triana, 2023). Three blood lead thresholds serve different purposes. The World Health Organization recommends that a blood lead concentration of 5 µg/dL or more should prompt identification and termination of the exposure source (World Health Organization, 2021); the United States reference value of 3.5 µg/dL is the 97.5th percentile of children aged 1–5 years and flags children exposed more than most (Ruckart et al., 2021); and 10 µg/dL is used here only descriptively. In the United States, decades of national biomonitoring have shown how blood lead declines and how it tracks poverty and old housing (Egan et al., 2021). Bangladesh had no comparable national measurement until 2025.

The 2025 Bangladesh Multiple Indicator Cluster Survey (MICS) added a blood lead module: the sampling protocol selected one child aged 12–59 months at random in each interviewed household with such a child, and venous blood was tested (Bangladesh Bureau of Statistics and UNICEF Bangladesh, 2026). The official report gives a prevalence of 38.4% at or above 5 µg/dL, 65.2% in Dhaka division and a rise from 30.2% in the poorest to 51.5% in the richest wealth quintile (Bangladesh Bureau of Statistics and UNICEF Bangladesh, 2026). Several analyses of the same children followed within months. The closest to ours is that of Nasif (2026), who showed that the wealth association reverses when children are compared with others in their own survey cluster: per SD of the wealth score, log blood lead was 0.101 higher nationally, 0.018 lower within districts and 0.038 lower within clusters. We extend these three scales to five, adding divisions and upazilas, and compare them with smooth spatial surfaces. In a medRxiv preprint (version 2), Hossain (2026) reported an adjusted odds ratio of 1.24 per wealth quintile for blood lead *≥*5 µg/dL, strongest in Dhaka, with non-response weighting and a survey bootstrap; Rony (2026), in an SSRN preprint, also found higher exposure with higher wealth, and Moin and Howlader (2026) deposited code for spatial autocorrelation, hotspot detection and spatial regression on the same data. Because these analyses share one sample, their agreement is reproduction within a survey, not independent replication.

Two same-survey studies add measured hazards and outcomes. Shimul et al. (2026), who also examined anaemia and early childhood stimulation, found the prevalence of blood lead *≥*5 µg/dL to be higher in the richest than in the poorest wealth quintile (adjusted prevalence ratio 1.99, 95% CI 1.76 to 2.25, from survey-weighted modified Poisson regression adjusted for age, sex, residence, maternal education and five nearby-source indicators) and higher with nearby battery and electronic-waste activity; their categorical, multiply adjusted contrast cannot be converted to the per-SD, age- and sex-adjusted and within-area differences reported here. Hassan et al. (2026), in *Foods*, mapped district prevalence alongside children’s nutritional status.

We therefore do not present the reversal as new. We use it as a benchmark for three questions that matter for exposure surveillance. First, how much does the geographic resolution of adjustment change the estimated wealth association? Household wealth is a useful tracer for this question because it is measured for every household and varies both within and between places. If adjustment at the scale of districts, sub-districts or smooth spatial surfaces already reproduces the within-cluster comparison, coarser and cheaper data suffice; if not, the survey’s cluster structure carries information that coarser data lose. The spatial confounding literature explains why the scale of adjustment matters and when smooth spatial terms can or cannot stand in for unmeasured local conditions (Dupont et al., 2022; Gilbert et al., 2025, 2026; Hodges and Reich, 2010; Keller and Szpiro, 2020; Paciorek, 2010). Second, do high-lead areas differ from low-lead areas by a shift of the whole blood lead distribution or by a heavier upper tail? A shift is more consistent with exposure that reaches most children in an area, and a heavier tail with a minority of highly exposed children, for example near point sources; the answer also bears on the common distributional shape that our prevalence model assumes. Third, which surveillance decisions survive plausible changes in the analysis? A ranked list of high-prevalence reporting domains is the obvious use of these data, but rankings of small areas can depend on weights, models and cut-offs, as composite environmental indices can (McVay et al., 2026). In a Research Square preprint, Islam (2026) asked a related prediction question, comparing case-finding across geographic units in repeated cluster splits, and concluded that the sample allocated to each upazila, not the absence of spatial structure, limits sub-district targeting. Our question is different: how certain is membership of a priority list of the 67 reporting domains, and how does it change with the weights, the spatial structure and the sample?

Our aims were: (i) to reproduce the official estimates and the same-survey benchmark, documenting denominators and weights; (ii) to describe how the household wealth association changes across nested administrative scales and spatial methods, with the information available at each scale; (iii) to describe whether high-lead domains differ from low-lead domains by a shift of the whole distribution or by a heavier upper tail; and (iv) to quantify how uncertain a domain priority list is, by validating the prevalence model that produces it and testing its stability across weights, spatial structures, cut-offs and a survey bootstrap of the whole procedure. Throughout, geography stands for shared local conditions, not for measured sources, and associations with wealth are descriptive.

## 2 Methods

### 2.1 Survey, participants and blood sampling

This is a cross-sectional secondary analysis. The 2025 Bangladesh MICS used a stratified two-stage design: 131 strata (urban and rural parts of the 64 districts, with the Dhaka North, Dhaka South and Chattogram city corporations as separate strata), 3,149 enumeration areas (primary sampling units, PSUs; here also called clusters or communities) and 20 households per PSU (Bangladesh Bureau of Statistics and UNICEF Bangladesh, 2026). Fieldwork ran from 24 February to 30 June 2025. Estimates are reported for 67 reporting domains (64 districts, with the three city corporations reported separately). The sampling protocol selected one child at random for blood collection in each interviewed household with at least one child aged 12–59 months (variable UF8A); venous blood was taken by a phlebotomist attached to each of 43 field teams, and a household soil sample was analysed by portable X-ray fluorescence (Bangladesh Bureau of Statistics and UNICEF Bangladesh, 2026). The report states that blood was tested in designated reference laboratories using validated methods; it does not state the assay, limit of detection or quality-control results. A same-survey preprint describes analysis by inductively coupled plasma mass spectrometry with calibration standards, blanks and quality-control samples (its section 2.3) (Patwary et al., 2026); the survey report does not document these details, and we could not check them against primary laboratory records. No value in the released data is coded below a detection limit, and the most common value accounts for 0.1% of results, so there is no visible censoring floor. The survey protocol, including blood and soil collection, was approved by the icddr,b Ethical Review Committee (PR-24113); caregivers gave written informed consent for biomarker collection and verbal consent for the interview (Bangladesh Bureau of Statistics and UNICEF Bangladesh, 2026).

Figure 1 shows the participant flow, coded from the source variables. The rosters of completed households listed 19,821 children aged 1–4 years (the sum of HH52B) in 17,874 households. The released file contained 17,132 selected-child records (UF8A) from 17,131 households in 3,139 of the 3,149 sampled PSUs. The difference of 2,689 compares a roster count with a record count: it is the 1,947 other eligible children in households with more than one, plus 743 households with an eligible child but no selected-child record, less one household with two records. Blood was collected from 10,661 selected children (62.2%; LT27 = 1). Of these, 10,634 had a valid laboratory result (C_labresult = 1), and 12 of those carried the sentinel value 999 and were excluded, leaving 10,622 children with a valid result (62.0% of those selected) in 2,985 PSUs (median 3 tested children per PSU), 537 upazila units, 67 reporting domains and 131 strata. Supplementary Table S1 gives the number of selected, collected and valid children and weighted percentages by sex, age, residence, division, wealth quintile and maternal education. The main reason for no collection was refusal (4,664 children). Within-cluster comparisons use the 10,241 children in the 2,604 PSUs with at least two tested children; the 381 children who are the only tested child in their PSU contribute nothing to them. Wealth and age are complete; maternal education is missing for 3 and piped water for 44 children, giving 10,619, 10,578 and 10,575 children for models that include education, water or both (Table 1 gives the denominator of every main model).

**Figure 1:**
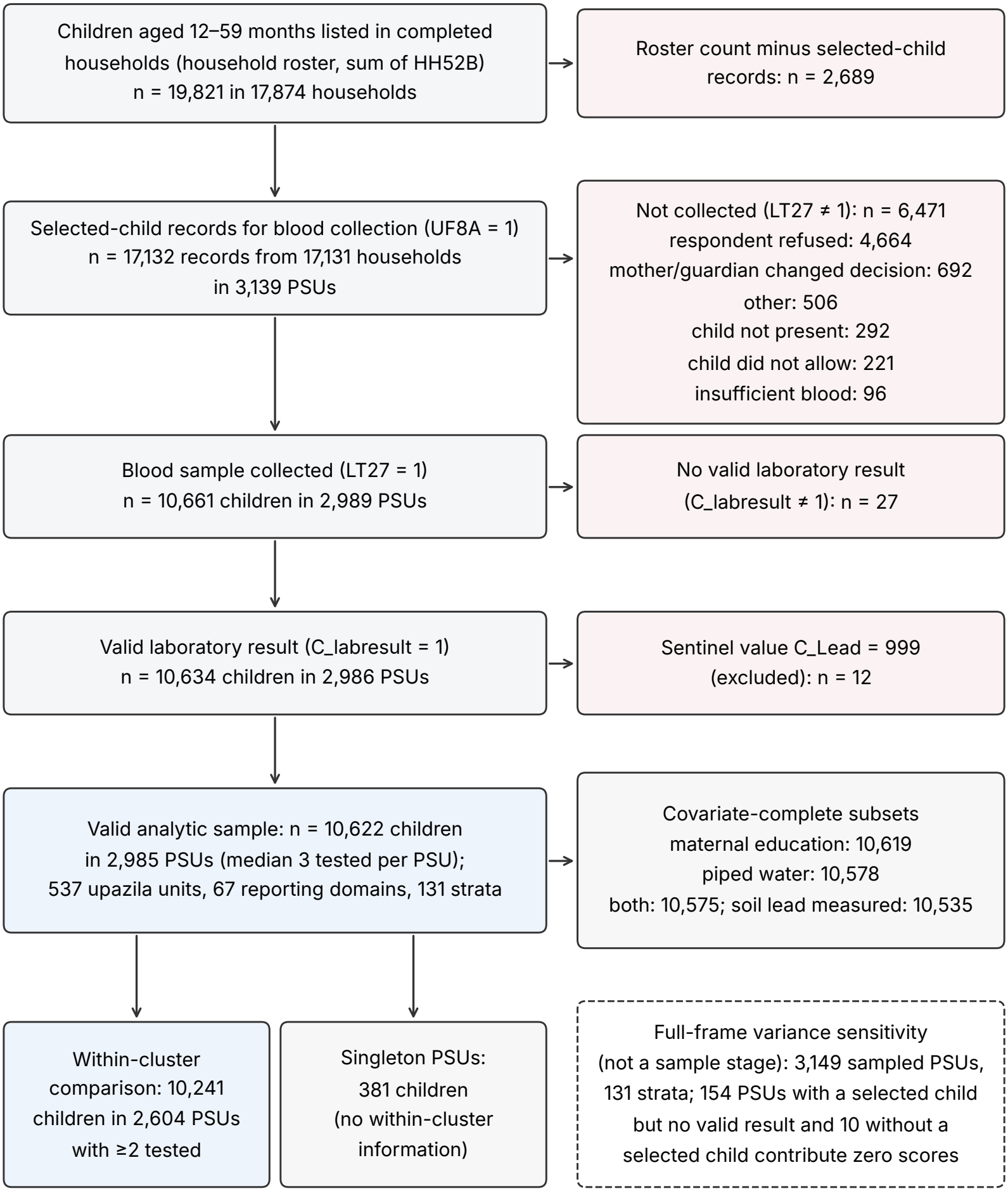
Participant flow and denominators. PSU, primary sampling unit (cluster). The first box is a roster count (children aged 1–4 years listed in completed households, sum of HH52B); the second counts selected-child records. Their difference of 2,689 is 1,947 other eligible children in households with more than one, plus 743 households with an eligible child but no selected-child record, less one household with two records. The dashed box shows the full survey frame used for the variance sensitivity calculation; it is not a stage of the sample, and primary ladder intervals use the 2,985 PSUs with a valid result.

**Table 1:** Denominators and the household wealth association at nested scales (supplied blood weight; age and sex adjusted). Units: number of units; units with at least two tested children (children in them), the information used by each fixed-effects comparison. Log BLL: % difference in geometric mean per SD of wealth; BLL *≥*5: difference in percentage points per SD; design-based 95% CI (Taylor linearisation on the PSUs of the analytic sample, normal critical values). Within and between: Mundlak slopes (% per SD) of the household’s deviation from, and of, the mean wealth of all completed households in the unit.

| Comparison | *N* | Units | Log BLL (95% CI) | BLL ≥5 (95% CI) | Within | Between |
|---|---|---|---|---|---|---|
| National, age and sex | 10,622 | 1 (10,622) | 12.27 (10.47, 14.09) | 9.37 (8.00, 10.74) | – | – |
| Division FE | 10,622 | 8; 8 (10,622) | 4.42 (2.80, 6.06) | 3.76 (2.38, 5.13) | 4.11 | 86.5 |
| Reporting-domain FE | 10,622 | 67; 67 (10,622) | −2.04 (−3.56, −0.49) | −1.03 (−2.46, 0.41) | −2.26 | 58.6 |
| Upazila FE | 10,622 | 537; 522 (10,607) | −3.81 (−5.15, −2.44) | −2.55 (−3.93, −1.17) | −3.33 | 41.9 |
| Cluster FE | 10,622 | 2,985; 2,604 (10,241) | −4.23 (−5.87, −2.57) | −3.11 (−4.93, −1.29) | −4.18 | 30.1 |

### 2.2 Weights and denominators

The blood-module weight supplied with the data (chblweight) is constant within every PSU. Appendix A of the survey report states that the randomly selected child’s weight is multiplied at tabulation by the number of eligible children in the household (Bangladesh Bureau of Statistics and UNICEF Bangladesh, 2026, p. 401); the released weight does not include that factor, and the number of children aged 1–4 (HH52B) varies within 845 tested PSUs (1,086 tested households had more than one eligible child). To learn which weight the official tables used, we recomputed the published prevalence table LT.11.1S under chblweight and under chblweight *×* HH52B. The audit covered 28 rows in seven groupings (total, sex, residence, division, age, maternal education and wealth quintile) and eight statistics per row: the five-category distribution, the percentage *≥*5 µg/dL, the arithmetic mean and the weighted number of children. The supplied weight reproduced all 224 audited cells to the printed decimal and the multiplied weight 38 of 224 (Supplementary Table S2). The audit did not cover the table’s rows for proximity to industrial sites, ethnicity and missing maternal education, or its distribution-total column, and the national weighted number (10,661) is fixed by construction. A tabulation that matches the published cells shows which weight reproduces them; it does not reveal the tabulation syntax used by the Bangladesh Bureau of Statistics. We use chblweight for all blood lead outcomes, which also makes our estimates comparable with the official and same-survey results. The non-response models are fitted to all selected children with the child weight (chweight), and the inverse-probability weights of tested children are rescaled to the chblweight total. In the multiplicity sensitivity analysis the factor is applied once: chblweight *×* HH52B for outcomes, and chweight *×* HH52B as the base weight of a refitted response model whose inverse-probability weights are rescaled to the multiplied blood-weight total.

The official table counts laboratory rejects and barcode mismatches in its denominator (all 10,661 collected samples). Valid positives over the weight of all collected samples give 38.355% (printed 38.4%) nationally and 65.174% (65.2%) in Dhaka division; with invalid assays treated as missing, as in all our analyses, the corresponding figures are 38.515% and 65.554%, so our percentages and the official ones have different denominators. The survey report prints a blood-collection completion rate of 65.3% beside 10,661 collected of 17,132 eligible; the unweighted ratio is 62.2% and the chweight-weighted ratio 60.89%, and we could not reproduce the printed rate from the released variables.

### 2.3 Outcome, exposure and covariates

The outcome is the natural logarithm of blood lead; effects are reported as percentage differences in the geometric mean, 100*{*exp(*β*) *−* 1*}*, and as absolute differences in the probability of blood lead *≥*5 µg/dL in percentage points (linear probability models). The exposure is the MICS household wealth (asset) score, standardised to the household-weighted mean (0.124) and standard deviation (SD, 1.030) of all completed households, so that one unit is one household-population SD. The score measures a household’s material position relative to others; because piped water is one of its components and maternal education has its own plausible exposure pathways (for example, food purchasing and hygiene), we treat both as comparators and examine how far they overlap with wealth rather than as confounders the primary estimand should remove. Age is categorical in completed years (2, 3 and 4 compared with 1). Maternal education is coded in three ways for three purposes: as six MICS categories in the adjusted sensitivity models, as a linear term per level (0–5) in the exposure-specific comparison of weights, and as a numeric predictor (0–5) in the response and imputation models. Piped water is a main drinking-water source with codes 11–14. Distances to Dhaka and to the nearest other divisional city are entered as log(1 + km).

### 2.4 Estimands and nested geographic scales

The primary estimand is the age- and sex-adjusted association between household wealth and log blood lead among children in the same cluster, estimated with cluster (community) fixed effects. It compares households that share local conditions; it is not the effect of an intervention on wealth, because occupation, housing, diet or residential sorting may still differ with wealth inside a cluster and residence may itself lie on a pathway from household resources to exposure (Gilbert et al., 2026). To see how the association depends on the scale of comparison we fitted a nested ladder: the age- and sex-adjusted national association, and division, reporting-domain, upazila and cluster fixed effects; the unadjusted national association is reported alongside. For each scale we also fitted a Mundlak decomposition (Bell and Jones, 2015; Mundlak, 1978): the household’s deviation from the mean wealth of all completed households in its unit (the within slope) and that unit mean (the between slope); their difference is the contextual association of unit wealth with the household’s own wealth held fixed. Sensitivity analyses, each fitted once as specified here, were: the binary outcome; same-sample models adding maternal education, piped water or both; a single wealth *×* urban interaction; omission of Dhaka division; a natural spline in wealth within clusters; and the alternative weights (Supplementary Table S3).

### 2.5 Spatial comparators

Smooth spatial models are the usual alternative when cluster indicators are not available. We fitted: linear terms in the (displaced) coordinates; natural splines in distance to Dhaka and to the nearest other divisional city; a thin-plate regression spline of location with smoothing parameters chosen by restricted maximum likelihood (Wood, 2003); and Spatial+, which removes the spatially smooth part of wealth before the outcome model (Dupont et al., 2022). The basis rank of the thin-plate and Spatial+ models was chosen by a diagnostic rule that does not use the wealth estimate: the smallest rank *k* in a grid from 20 to 500 for which the effective degrees of freedom of both the wealth and the outcome smooths stayed at or below 80% of *k −* 1 and the *k*-index of cluster-mean residuals (Wood, 2017) showed no remaining neighbour correlation (permutation *p ≥*0.05) (Supplementary Table S4). Restricted spatial regression (Hanks et al., 2015; Khan and Calder, 2022), whose wealth coefficient here equals that of the model with linear coordinates, a Gaussian BYM model (structured and unstructured reporting-domain effects) and spatial double machine learning (Chernozhukov et al., 2018) with cluster-grouped and spatially blocked cross-fitting are reported in the Supplementary Methods (Supplementary Table S5).

### 2.6 Variance estimation and interval types

Each interval is labelled by its type. Regression intervals in the text, Table 1 and Figure 2 are design-based 95% confidence intervals from Taylor linearisation with strata and PSUs (Binder, 1983; Lumley, 2004), computed on the PSUs that contain the analysed children (for the full sample, 2,985 PSUs), with normal critical values and no small-sample factor for absorbed fixed effects. Recomputed on the full design frame of 3,149 PSUs, with zero contributions from PSUs outside the analysed subpopulation, standard errors changed by at most 3%; for the national association the standard error of the log-scale slope was 0.008224 on the analytic subset and 0.008423 on the full frame (95% CI 10.47 to 14.09% and 10.43 to 14.14%). The residence-interaction and Dhaka analyses use full-frame domain estimation. The CR1 factor 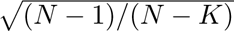 that could be applied to the division, domain and upazila rungs is 1.0006, 1.0034 and 1.0265 (Supplementary Table S6); cluster fixed effects need none because clusters are nested within PSUs (Cameron and Miller, 2015). Three bootstraps serve different purposes: a Rao–Wu rescaling bootstrap (Rao and Wu, 1988) over the strata and tested PSUs (200 replicates) refitted the main estimators, including both stages of Spatial+ and all smoothing parameters; a Rao–Wu bootstrap over the same PSUs (300 replicates) gave the sampling variances of domain direct statistics; and a stratified bootstrap over the PSUs of all selected children (200 replicates) refitted the targeting procedure, including the non-response model. Multiple-imputation intervals combine 20 imputations by Rubin’s rules; model-based domain prevalence intervals are 95% intervals of model draws, and rank intervals are 90% intervals of simulated ranks.

**Figure 2:**
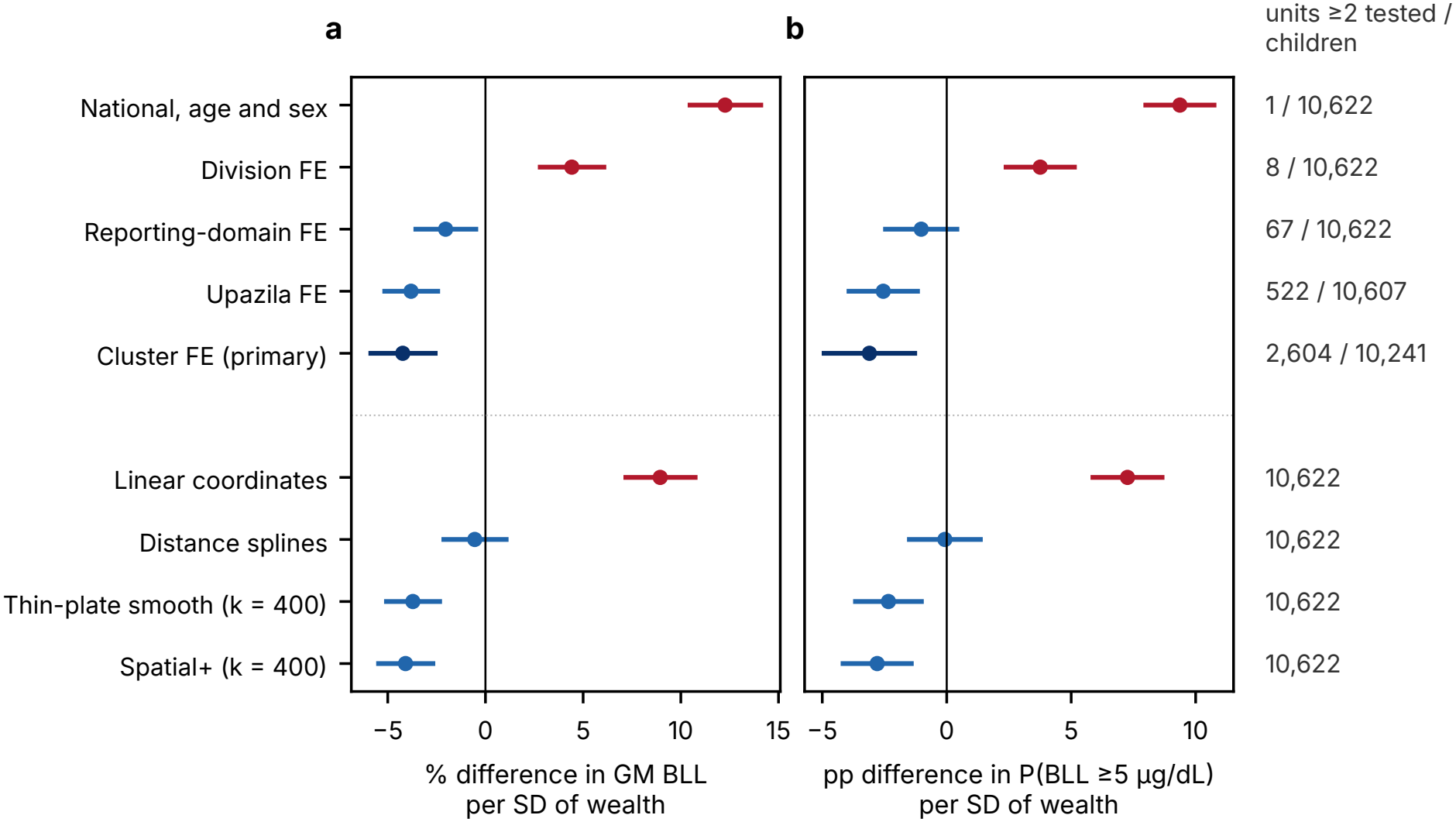
Household wealth and child blood lead at nested geographic scales and with spatial comparators. (a) Percentage difference in geometric-mean blood lead per household-population SD of wealth. (b) Difference in the probability of blood lead *≥*5 µg/dL, percentage points per SD (linear probability model). All models adjust for age and sex. Points and bars: estimates and design-based 95% confidence intervals (Taylor linearisation on the PSUs of the analytic sample, normal critical values, no additional small-sample factor). Right margin: for fixed-effects rows, units with at least two tested children / children in them, the information used by each comparison; for spatial comparators, the number of children (all use the full sample). Thin-plate and Spatial+ at the selected basis rank *k* =400.

### 2.7 Non-response

Blood was not collected from 6,471 selected children (37.8%). We modelled the probability of a valid result among all selected children by logistic regression weighted by the child weight (chweight), with child, household and place covariates and stratum indicators (model A), adding phlebotomist team in model B. Three predictors with a few missing values among selected children (maternal education 4, piped water 75, finished floor 63) were median-filled; the response models also include missingness indicators, and the covariate matrix of the imputation model below uses the filled values without indicators. The fixed-effects outcome models use complete cases. Inverse-probability weights equal the child weight divided by the fitted probability (floored at 0.05), rescaled so that tested children sum to the blood-weight total. We report balance for nine covariates against all selected children, weight quantiles, the number of probabilities below the floor, Kish effective sample sizes, and support by residence, domain and fifths of the wealth score among selected children (unweighted quantile groups, not the MICS wealth quintiles) (Supplementary Table S7). For selective refusal not explained by these covariates, a delta-adjustment analysis imputed log blood lead for untested children (*M* = 20) from a model with age, sex, within- and between-cluster wealth, education, water, floor, residence, distance splines, domain effects and a cluster random intercept, drawing coefficients, cluster effects and residuals in each imputation; it then added *δ* log units per SD of wealth to the imputed values and combined estimates by Rubin’s rules (Rubin, 1987) (Supplementary Figure S1).

### 2.8 Fieldwork and coordinate checks

Earlier checks (Supplementary Methods) examined phlebotomist teams, collection month and laboratory order. Cluster fixed effects absorb any offset shared by the children a team tested in a cluster, but team differences can still affect comparisons between domains. The MICS GPS readme states only that cluster coordinates were displaced at the upazila level (UNICEF MICS Programme, 2025); it gives no distances, so we assumed those used in Demographic and Health Surveys (up to 2 km for urban and 5 km for rural clusters, with 1% of rural clusters up to 10 km) (Burgert et al., 2013). Upazila polygons are not distributed, so the check is a domain- and centroid-constrained approximation and a stress test of the released coordinates, not a test against true upazila boundaries. We displaced each cluster a second time, 40 times, accepting a draw only if it stayed inside its reporting-domain polygon and kept the same nearest upazila centroid (the unweighted mean location of the upazila’s sampled clusters), and refitted the distance, thin-plate and Spatial+ models. For 476 of the 2,985 tested clusters (15.9%) the nearest centroid belongs to a different upazila from the coded one, so the centroid rule only approximates the upazila assignment.

### 2.9 Simulation

A simulation study, reported following the ADEMP structure (Morris et al., 2019), kept the real design, weights, wealth, age, sex and coordinates fixed and generated log blood lead with a true within-cluster slope of *−*0.04 per SD. Its eight scenarios (S0–S7) ranged from no place effect, through smooth, stepped (domain or upazila), Gaussian-process and wealth-linked place surfaces and place acting through cluster wealth context, to a household-level confounder correlated with wealth inside clusters and slopes that differed between rural and urban areas. The Supplementary Methods and Supplementary Table S8 describe the design, and Supplementary Table S9 gives the results with their Monte Carlo standard errors.

### 2.10 Domain distributions and priorities

For each reporting domain we computed survey-weighted direct estimates of the mean, SD, within-cluster SD and percentiles of log blood lead (age- and sex-adjusted for this purpose) and of the prevalence above 3.5, 5 and 10 µg/dL (raw values), with sampling variances from 300 Rao–Wu replicates. Errors-in-variables slopes of domain percentiles and log SDs on the domain mean distinguish a shift of the whole distribution (percentile slopes of 1) from a heavier upper tail; we tested equivalence of each percentile slope to 1 within *±*0.20 with two one-sided tests (Schuirmann, 1987) and compared each domain’s standardised 90th and 95th percentiles with the pooled shape, using Holm’s correction (Holm, 1979). Across the central 90% of domain means (a span of 0.99 log units), a slope of 0.8 or 1.2 would move a percentile by up to 0.20 log units (about 22%) more or less than the mean; smaller departures are compatible with the common standardised shape that the prevalence model assumes. The age and sex adjustment was refitted in every replicate.

Prevalence estimates come from one fitted distribution per domain: a spatial Fay–Herriot model with BYM2 structure on the queen-contiguity graph of the 67 domains for the domain mean of log blood lead (covariates: domain-weighted means of log(1+km) distance to Dhaka and to the nearest other divisional city, and urban share) (Besag et al., 1991; Fay and Herriot, 1979; Riebler et al., 2016), a Fay–Herriot model for the log SD with the smoothed mean as a plug-in covariate, and a pooled empirical standardised shape. Separate sets of 4,000 draws from the mean and spread models, each preserving between-domain covariance but not the dependence between mean and spread, give prevalence, ranks and the probability of being among the top 10, 15 or 20 domains; domains are sorted by their median simulated rank. These model probabilities are conditional on the fitted models, with domain sampling variances held at their estimated values.

We validated the model in three ways. Leave-one-domain-out prediction of the held-out direct mean re-estimated the variance and spatial-mixing parameters in every fold. For the quantity the ranking uses, each domain’s prevalence above 5 and 10 µg/dL was predicted from the other 66 domains (mean, spread and shape all refitted) and compared with its direct estimate, against a Fay–Herriot smoother of direct prevalence on the logit scale. Both methods’ predictions were turned into predictive distributions of the observed direct prevalence by the same bounded sampling model: a binomial count with effective sample size *n/d*, where *n* is the number of tested children in the domain and *d* the median design effect of direct prevalence across domains (1.33 at *≥*5 and 1.02 at *≥*10 µg/dL). This model keeps predictions inside [0, 1] and gives observed zeros (three domains at *≥*10 µg/dL) positive probability. It is an effective-sample-size approximation to a weighted direct prevalence, which need not fall on the binomial grid of *k/n* values; the PIT is therefore randomised at the atoms. The outcome models are trained on 66 domains in each fold, but *d* was estimated across all 67 domains before the fold loop; re-estimating it from the 66 training domains of each fold is a sensitivity analysis. We report the continuous ranked probability score (CRPS) (Gneiting and Raftery, 2007), coverage of central 90% predictive intervals and the randomised probability integral transform (PIT), overall and for the 14 domains with the highest direct prevalence at each threshold; a Gaussian sampling approximation and a domain-specific design effect are sensitivity analyses. Because the upper-tail subsets are selected on the observed outcome, regression to the mean favours negative prediction errors there, and the subset comparison is descriptive.

To test the decision itself, we refitted the ranking with two other spatial structures—a symmetric four-nearest-neighbour graph between the mean locations of each domain’s tested children (approximate kilometre projection; 164 edges, against 157 for queen contiguity) and independent domain effects—each crossed with four weights: supplied, model-A response, and each multiplied by the number of eligible children (Supplementary Table S10). A stratified bootstrap over the strata and PSUs of all selected children (200 replicates) refitted the whole procedure— domain statistics, both Fay–Herriot models, the shape and, for the response-weighted version, the non-response model—under the supplied and model-A weights with the queen graph, holding domain sampling variances at their full-sample values; it ranked each replicate’s mean predicted prevalence and recorded how often each domain entered the top 10, 15 and 20. With 200 replicates, a selection frequency of 0.90 has a Monte Carlo SE of about 0.021. Finally, we contrasted prevalence ranks with population-burden ranks, where burden is modelled prevalence times the domain’s share of children aged 1–4.

### 2.11 Software, verification and use of generative AI

Analyses used Python 3.13 with NumPy, pandas, SciPy, scikit-learn and Matplotlib at the versions pinned in the code release. Design-based estimates were checked against an earlier, independent R/Stan implementation (survey, cmdstanr), whose code is released for provenance; agreement is reported as cross-implementation agreement with its previously produced tables, not as a re-estimation of the Stan models. The archival run of the whole pipeline used no cached results; its log records the software environment, checksums of inputs, code and outputs, and every comparison with the reference tables. A script fills the tagged numbers of the LaTeX sources from the analysis outputs, then compares the tagged values in the generated LaTeX sources with the formatted outputs and stops with an error on any mismatch. Separate checks compare figure-input data, threshold counts, the upper-tail sets and supplementary citation order with the outputs, and confirm that deliberately corrupted inputs are rejected (both sets of checks are tabulated at the end of the supplement). A separate readiness scan searches the compiled PDF text for draft markers, missing declaration fields and, in the anonymous version, author names. These checks do not cover numbers quoted from other sources or the wording of captions and definitions. Claude (Anthropic) was used under the authors’ direction to draft and edit text, to search for and check literature, and to write and check the analysis, plotting and verification code; code was accepted only after it ran end to end on the restricted data and matched the 224 audited cells of LT.11.1S across seven groupings and, where available, the earlier R/Stan results. The model did not generate or alter data. The code-only release (no survey data) will be deposited in a public repository with a DOI on journal publication and is available from the corresponding author on request. Reporting follows STROBE for cross-sectional studies (von Elm et al., 2007); the checklist is in the supplement.

## 3 Results

### 3.1 Official estimates and the same-survey benchmark

Using all 10,661 collected samples as the denominator reproduced the official national prevalence of 38.4% (38.355%). Among the 10,622 children with valid results, prevalence was 38.51% at *≥*5 µg/dL (95% CI 37.19 to 39.84), 66.18% at *≥*3.5 µg/dL and 7.14% at *≥*10 µg/dL, and the geometric mean was 4.42 µg/dL (4.35 to 4.49). With the multiplicity-adjusted weight the national prevalence was 38.49%. Expressed per SD of the wealth score among the tested children (unweighted SD 0.896 score units, against 1.030 in the household population), our coefficients were 0.101, *−*0.018 and *−*0.038 on the log scale nationally, within reporting domains and within clusters (the last on the 10,241 children in non-singleton clusters). These match the 0.101, *−*0.018 and *−*0.038 reported by Nasif (2026) at their reported precision when the tested-child SD of 0.896 is used; Nasif does not state which SD was used (Supplementary Table S11). Because both analyses use the same children, this is a reproduction, not a replication.

### 3.2 How variation is distributed across scales

Table 2 gives the increment in adjusted *R*^2^ for each nested scale. Divisions accounted for 17.8% of the variance of log blood lead, reporting domains for a further 8.8%, upazilas 8.2% and clusters 8.7%; the remaining 56.5% was not explained by the nested group means and includes differences between children in the same cluster. Half of the variance of household wealth (50.8%) lay within clusters. The SD of wealth around the tested-children cluster mean was 0.57, against 0.92 overall, and the median within-cluster range was 1.05 SD. Between reporting domains, distance to Dhaka and to the nearest other divisional city, with urban share, accounted for 63% of the model-estimated between-domain variance of mean log blood lead (Fay–Herriot models with independent domain effects: 0.076 without and 0.028 with these covariates).

**Table 2:** Variance explained by nested geographic scales: increment in adjusted *R*^2^ (%) of the survey-weighted group means at each scale; the last column is the remainder not explained by the nested group means, which includes differences between children in the same cluster.

| Variable | Division | Domain | Upazila | Cluster | Remainder |
|---|---|---|---|---|---|
| Log blood lead | 17.8 | 8.8 | 8.2 | 8.7 | 56.5 |
| BLL ≥ 5 µg/dL | 14.1 | 6.5 | 5.8 | 5.2 | 68.5 |
| Household wealth (asset score) | 12.1 | 16.2 | 9.5 | 11.5 | 50.8 |
| Piped drinking water | 11.9 | 23.7 | 9.8 | 7.5 | 47.1 |
| Mother’s education | 1.2 | 2.7 | 5.6 | 7.5 | 83.0 |

### 3.3 The wealth association across geographic scales

Figure 2 and Table 1 show the nested ladder. Without any adjustment the national association was +12.25% (10.46 to 14.08) per SD (blood lead *≥*5 µg/dL: +9.35 (7.98 to 10.73) percentage points), and adjustment for age and sex changed it little. The age- and sex-adjusted national association was +12.27% (10.47 to 14.09) per SD; within divisions it was +4.42% (2.80 to 6.06), within reporting domains *−*2.04% (*−*3.56 to *−*0.49), within upazilas *−*3.81% (*−*5.15 to *−*2.44) and within clusters *−*4.23% (*−*5.87 to *−*2.57). For blood lead *≥*5 µg/dL the corresponding differences were +9.37 (8.00 to 10.74) and *−*3.11 (*−*4.93 to *−*1.29) percentage points per SD nationally and within clusters. The Mundlak decomposition separated the two components at every scale: the within-cluster slope was *−*4.18%, while a one-SD higher cluster mean wealth was associated with a +30.12% difference in geometric-mean blood lead with the household’s deviation held fixed (contextual contrast +35.80%). At the scale of divisions the between slope was +86.45%.

Spatial comparators moved towards the within-cluster estimate as their resolution increased (Figure 2, lower rows). Linear coordinates reduced the national association from +12.27% to +8.94% (restricted spatial regression gives the same estimate; Supplementary Methods). Distance splines gave *−*0.55% (*−*2.13 to 1.06). The diagnostic rule selected a basis rank of 400, where the thin-plate smooth gave *−*3.72% (*−*5.07 to *−*2.34) and Spatial+ *−*4.09% (*−*5.47 to *−*2.69). At selected ranks, Spatial+ gave *−*0.55%, *−*2.55%, *−*3.38%, *−*4.05% and *−*4.01% at ranks 20, 50, 150, 300 and 350, and *−*4.25% at 500; the thin-plate smooth gave *−*0.45%, *−*2.33%, *−*3.14%, *−*3.66%, *−*3.67% and *−*3.83% at the same ranks (Supplementary Table S4 gives the full ten-rank grid). The ratio of survey-bootstrap to linearisation standard errors ranged from 0.96 to 1.03.

### 3.4 Sensitivity analyses

On the 10,619 children with maternal education, the within-cluster association was *−*4.24% without and *−*2.69% (*−*4.51 to *−*0.84) with categorical maternal education: adding maternal education attenuated the association by about one third in the same children, and the binary outcome difference changed from *−*3.11 to *−*1.52 (*−*3.53 to 0.49) percentage points. Adding piped water left the estimate at *−*4.35%, and both covariates gave *−*2.78%. Nationally, adjusting for maternal education strengthened the positive association (+17.86%). The multiplicity-adjusted weight gave *−*4.20% within clusters (+11.81% nationally), and the model-A response weight *−*4.29%. The single wealth *×* urban interaction gave within-cluster slopes of *−*4.42% (*−*6.37 to *−*2.43) in rural and *−*3.82% (*−*6.77 to *−*0.78) in urban areas (interaction term +0.63%, 95% CI *−*3.06 to 4.46; *p* =0.74). Omitting Dhaka division strengthened the within-cluster association to *−*5.29% (*−*7.08 to *−*3.47; *n* =8,832); within Dhaka division alone it was *−*0.09% (*−*3.99 to 3.97). A natural spline in wealth did not depart from a linear decline within clusters (design-based Wald test of the three non-linear terms, *χ*^2^_3_ =1.74, *p* =0.63; Supplementary Figure S2).

Household soil lead was weakly related to blood lead: the child-level Spearman correlation was 0.044, and within clusters blood lead differed by +6.02% (*−*0.30 to 12.74) per log unit of soil lead, an imprecise estimate. Spatial double machine learning gave *−*4.10% (*−*5.80 to *−*2.36) with cluster-grouped cross-fitting and estimates closer to zero when whole upazilas or spatial blocks were held out of each fold (Supplementary Methods; Supplementary Table S5). Across 40 domain- and centroid-constrained re-displacements, the distance-model estimate ranged from *−*0.60 to *−*0.42% (main *−*0.55%), the thin-plate estimate from *−*3.78 to *−*3.54% and Spatial+ from *−*4.17 to *−*3.89%; 18.7% of draws had to be redrawn. Laboratory order did not drift within clusters (0.03% per 1,000 samples, 95% CI *−*1.96 to 2.06), whereas phlebotomist teams differed within domains (permutation *p* =0.001); adding team indicators to domain fixed effects gave *−*2.28%.

### 3.5 Non-response

Tested children were older, poorer and more often rural than untested selected children. Model-A response weights reduced the largest absolute standardised difference across the nine covariates from 0.127 to 0.005; no fitted probability fell below the 0.05 floor in model A (37 in model B, none of them tested). The Kish effective sample size was 7,099 under the supplied weight and 6,767 under model A. National prevalence changed from 38.51% to 38.58%. Under model A the wealth estimates changed by at most 0.51 and the education estimates by at most 0.25 points on the percentage scale, whereas the national piped-water association changed by *−*1.53 points on the geometric-mean percentage scale (from 41.01% to 39.48%), which is not a change in prevalence. In the delta-adjustment analysis the within-cluster estimate reached zero at *δ* =0.108 log units per SD of wealth and its upper 95% limit at *δ* =0.070; for upazila and domain fixed effects these values were 0.078 and 0.042, and 0.040 and 0.004. These crossings depend on the imputation model and do not establish how large unobserved selective refusal could plausibly be.

### 3.6 Simulation

In scenarios S0–S5, where every place effect was shared within clusters, cluster fixed effects were nearly unbiased (bias *−*0.06 to +0.13 percentage points; Monte Carlo SE at most 0.06), whereas coarser fixed effects and smooth spatial surfaces were biased in some scenarios, most when place acted at the upazila scale or through cluster wealth context (Supplementary Table S9; Supplementary Figure S3). A household-level confounder inside clusters (S6) biased the within-cluster estimate by *−*1.78 percentage points (coverage 45.3%), close to the omitted-variable prediction of *−*1.70, and no geographic adjustment removed it.

### 3.7 Domain distributions: a shift, not a tail

Across the 67 domains, percentiles of age- and sex-adjusted log blood lead rose in parallel with the domain mean (Figure 3): errors-in-variables slopes were 0.95 (0.90 to 1.03) for the 10th, 1.00 (0.96 to 1.02) for the 50th, 1.01 (0.95 to 1.07) for the 90th and 1.00 (0.90 to 1.13) for the 95th percentile, each equivalent to 1 within *±*0.20, which is compatible with a broadly shared distributional shape within that margin. The total log SD did not change with the mean (slope *−*0.058, 95% interval *−*0.158 to 0.023), and the within-cluster log SD narrowed (*−*0.220, 95% interval *−*0.353 to *−*0.107). No domain’s standardised 90th or 95th percentile differed from the pooled shape after Holm correction (6 and 7 domains at unadjusted *p <* 0.05, against about 3 expected by chance); with 67 domains this check has limited power.

**Figure 3:**
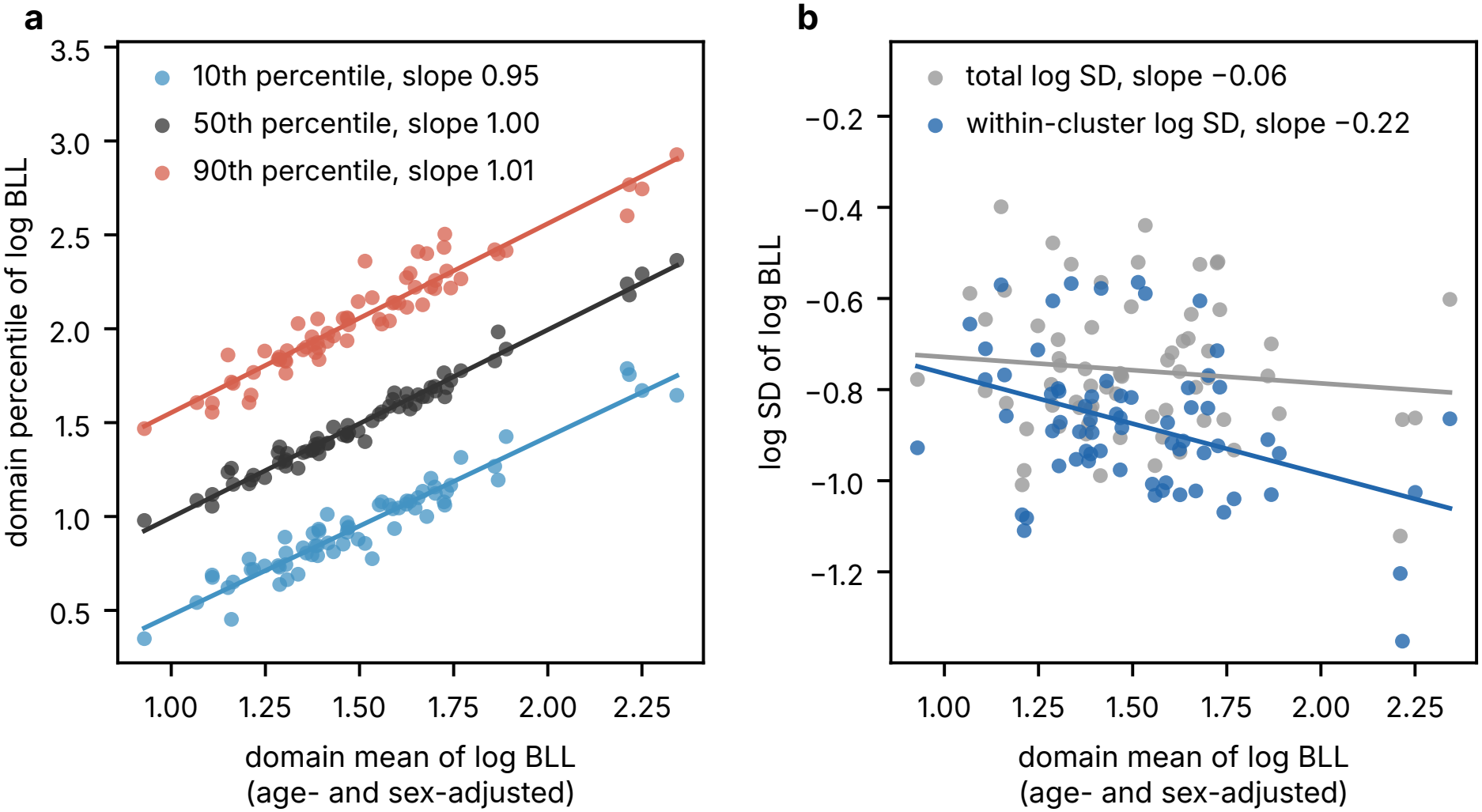
Distribution of age- and sex-adjusted log blood lead across the 67 reporting domains. (a) Domain 10th, 50th and 90th percentiles against the domain mean; lines show errors-in-variables slopes (slope 1: the whole distribution shifts). (b) Total and within-cluster log SD against the domain mean. Threshold prevalences elsewhere use unadjusted blood lead.

### 3.8 Domain priorities and their uncertainty

The BYM2 model with covariates predicted held-out domain means best (CRPS 0.0584 with variance parameters fixed and 0.0586 with them re-estimated in every fold, against 0.1568 for an independent-effects model without covariates); its 95% intervals covered 63 of 67 held-out means, and the spatial-mixing parameter sat at its upper boundary. Under the common bounded sampling model, the distributional model and the direct-prevalence smoother predicted held-out direct prevalence about equally well (Supplementary Table S12). At *≥*5 µg/dL the CRPS was 4.13 and 4.14 percentage points and central 90% intervals covered 60/67 and 59/67 domains; at *≥*10 µg/dL the CRPS was 1.99 and 1.95, with coverage of 56/67 (84%) and 59/67 (88%). Among the 14 domains with the highest direct prevalence at each threshold, both methods predicted lower values than observed on average (mean error *−*2.45 and *−*2.94 points at *≥*5, *−*1.67 and *−*2.09 at *≥*10) and covered 11/14 and 11/14 at *≥*5 and 9/14 and 11/14 at *≥*10; selection on the observed outcome favours such negative errors. Re-estimating the design effect from the 66 training domains of each fold moved it little (1.334 to 1.335 at *≥*5 and 1.015 to 1.024 at *≥*10 µg/dL). Across all 67 domains, the largest change in mean CRPS was 0.00033 percentage points. In the threshold-specific upper fifth, the largest change was 0.00133 points, for the distributional model at *≥*10 µg/dL. Coverage changed only for that model and threshold: 55/67 domains against 56/67, and 8/14 of the upper fifth against 9/14. The smoother covered 61/67 domains at *≥*10 µg/dL with either design effect; this differs from the 59/67 above only because the paired sensitivity comparison uses its own Monte Carlo draws.

At *≥*10 µg/dL, the distributional model covered 9 of the 14 domains with the highest observed direct prevalences (8 of 14 with fold-specific design effects). Selecting domains on high observed prevalence favours negative prediction errors. The direction of error for domains selected by modelled prevalence requires a separate comparison. Under the supplied weight and the queen graph, 9 domains had a model probability of at least 0.90 of being among the 15 with the highest prevalence of blood lead *≥*5 µg/dL and 45 a probability of at most 0.10, leaving 13 uncertain (Figure 4; Supplementary Table S13). With model-A response weights the count fell to 8: Brahmanbaria moved from 0.921 to 0.839. The largest change in a domain’s modelled prevalence between the two weights was *−*3.9 percentage points (Chattogram City Corporation, response minus supplied weight). Replacing the queen graph by the four-nearest-neighbour graph gave 10 domains under the supplied weight (Kishoreganj 0.908, Brahmanbaria 0.903), and independent domain effects gave 8 (Brahmanbaria 0.845). Across the four weights and three spatial structures the count ranged from 8 to 10, and eight domains met the threshold in all twelve fits: Chandpur, Dhaka, Dhaka North City Corporation, Dhaka South City Corporation, Gazipur, Munshiganj, Narayanganj and Narsingdi (Supplementary Table S10). These eight domains form one contiguous block, from Gazipur and Narsingdi north and east of Dhaka city to Chandpur in the south-east (Figure 5). For the top 10 the count was 7 in every fit, and for the top 20 it ranged from 12 to 15. In the survey bootstrap that refitted the whole procedure, 10 domains entered the top 15 in at least 90% of replicates under the supplied weight and 9 under refitted response weights. These frequencies answer a different question from the model probabilities and carry Monte Carlo error (SE about 0.021 near 0.90): Kishoreganj entered the top 15 in 188/200 replicates (0.940) although its model probability was 0.888, and Brahmanbaria in 183/200 (0.915) against a model probability of 0.921. Ranking by population burden instead of prevalence changed the list: the rank correlation was 0.80, and 10 of the 15 domains with the highest prevalence were also among the 15 with the largest expected share of children above 5 µg/dL. Rankings at 5 and 10 µg/dL agreed closely (rank correlation 0.966; Supplementary Figure S4).

**Figure 4:**
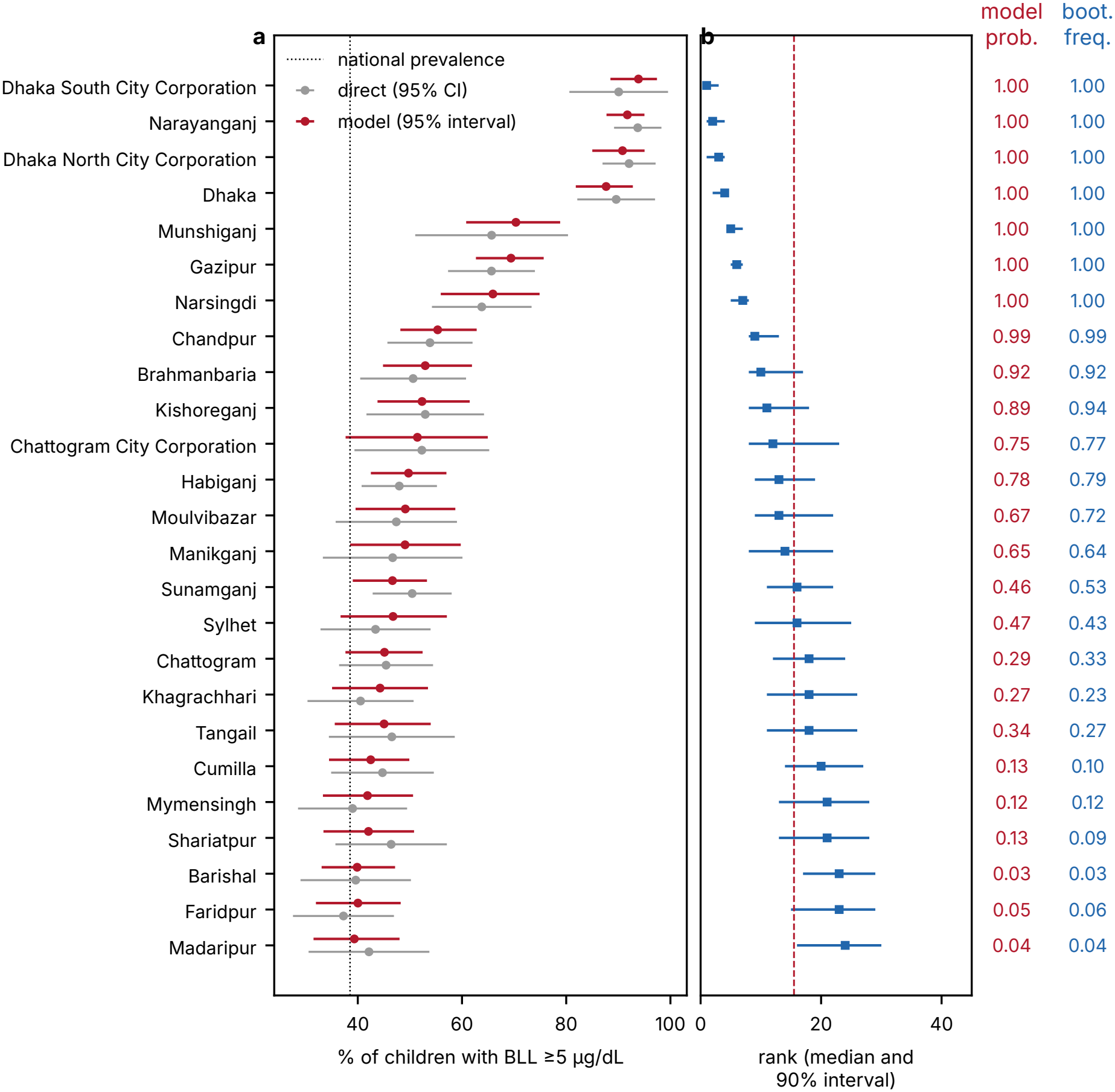
The 25 reporting domains with the highest median simulated rank for blood lead *≥*5 µg/dL, supplied weight and queen-contiguity graph. (a) Direct survey estimates with design-based 95% confidence intervals (grey) and model estimates with 95% intervals of model draws (red); dotted line: national prevalence. (b) Median rank with 90% rank interval; dashed line: top-15 cut-off. Right columns: model probability of being in the top 15, conditional on the fitted models (red), and bootstrap frequency, the share of 200 survey-bootstrap replicates refitting the whole procedure in which the domain was in the top 15 (blue; Monte Carlo SE about 0.021 at 0.90). The two can coincide after rounding but answer different questions.

**Figure 5:**
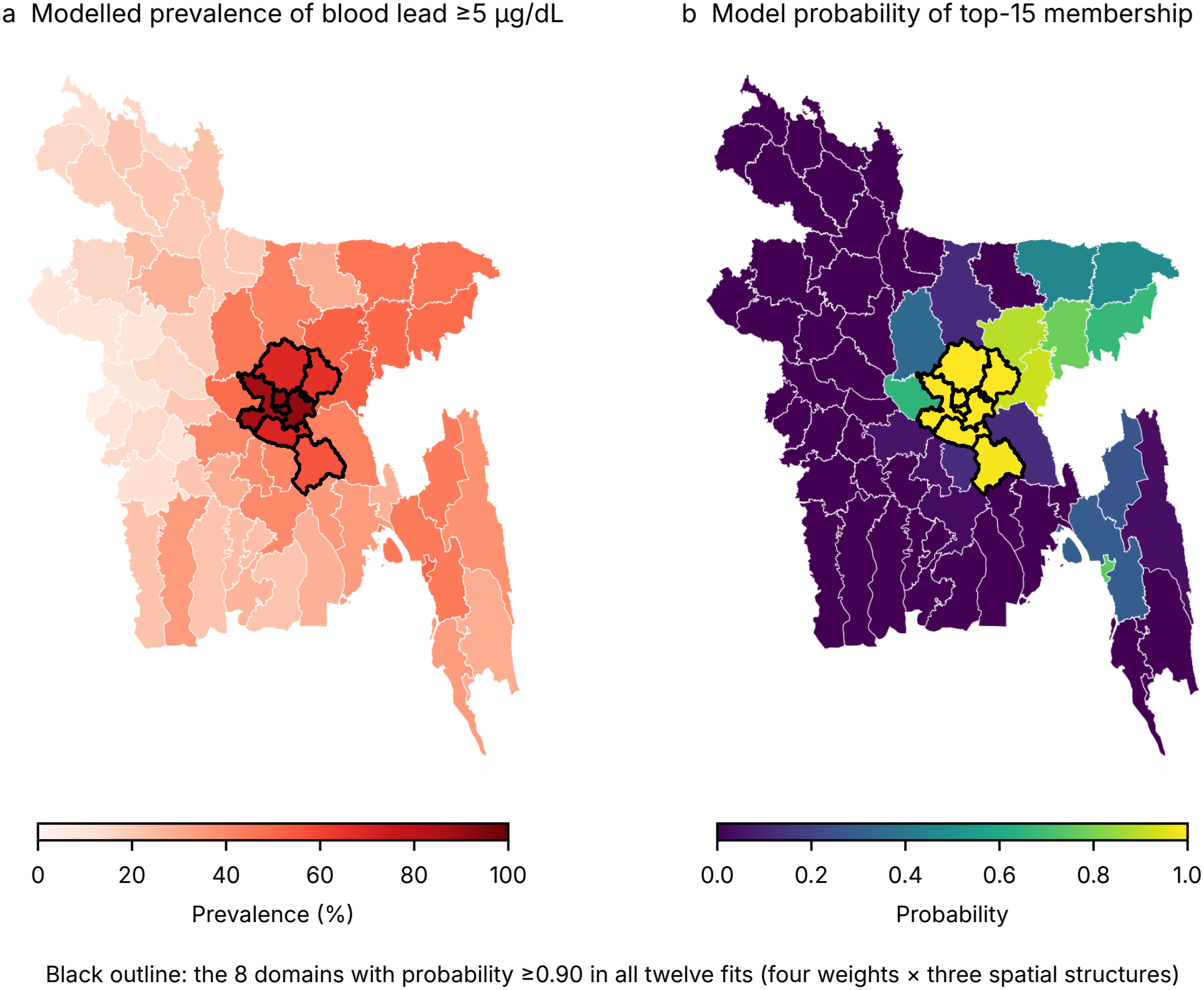
Modelled prevalence and priority status of the 67 reporting domains, supplied weight and queen-contiguity graph. (a) Modelled prevalence of blood lead *≥*5 µg/dL. (b) Model probability of being among the 15 domains with the highest modelled prevalence. Black outlines: the eight domains with a probability of at least 0.90 under all four weights and all three spatial structures. Supplementary Figure S4 adds the map for *≥*10 µg/dL and numbers the domains.

## 4 Discussion

### 4.1 Principal findings

In Bangladesh’s first national blood lead survey, the sign and size of the household wealth association depended on the geographic scale of comparison. The positive age- and sex-adjusted national association weakened within divisions, reversed within reporting domains and was most negative within upazilas and clusters. This reproduces, on the same children and at the precision reported, the reversal reported by Nasif (2026); our contribution is to show how the estimate changes with each scale of adjustment and each smooth spatial method, and how uncertain the domain priorities that surveillance would use are. High-lead domains differed from low-lead domains mainly by a shift of the whole blood lead distribution rather than by a heavier upper tail.

### 4.2 How much does geographic resolution change the wealth association?

Domain adjustment yielded *−*2.04%, compared with *−*3.81% within upazilas and *−*4.23% within clusters, and distance to cities gave *−*0.55%. Smooth spatial models came close to the within-cluster estimate at high basis ranks: Spatial+ gave *−*4.05% at rank 300 and *−*4.09% at the rank of 400 chosen by residual diagnostics for about 3,000 cluster locations, whereas with 20 or 50 basis functions, close to common defaults (30 for a two-dimensional thin-plate smooth in mgcv), it gave *−*0.55% and *−*2.55% and the thin-plate smooth *−*0.45% and *−*2.33%. Because the public coordinates are displaced within upazilas, any smooth finer than a few kilometres is partly a model of the displacement, although our constrained re-displacement stress test changed the estimates little. In this survey, cluster-level comparisons therefore used information that adjustment for reporting domains or for low-rank smooth surfaces did not. This agrees with Islam (2026), who found that finer targeting units did not improve case-finding because each upazila holds few tested children: the survey resolves within-cluster contrasts well, but estimates for individual small areas remain noisy.

### 4.3 What the place contrast represents

Geography here is a proxy for conditions that children in the same place share, not a measured source. The one source measured at the household level, soil lead, was only weakly related to blood lead within clusters, and that estimate was imprecise, which is weak evidence for any particular pathway. Remediation studies of abandoned battery-recycling sites in Bangladesh show that local sources can be large and can be reduced (Chowdhury et al., 2021; Rahman et al., 2026), and adulterated turmeric is a documented national source (Forsyth et al., 2019, 2023), but these data cannot identify which pathway dominates nationally. The survey report’s figure that 80.6% of children in households near industrial areas had blood lead *≥*5 µg/dL comes from Table LT.11.1S, where proximity was assigned from the 2016–2020 Toxic Sites Identification Program database (Bangladesh Bureau of Statistics and UNICEF Bangladesh, 2026); it is an externally quoted, unadjusted contrast that rests on a weighted count of 661 children, lies outside our audit of that table and is not evidence of source attribution. Nor do the results show that poverty protects children, that screening would be effective, or that a universal intervention is needed; within clusters the poorer children had higher blood lead, and adding maternal education attenuated that difference in the same 10,619 children.

The within-cluster reversal came mainly from outside Dhaka division: without Dhaka division the within-cluster association was *−*5.29% (95% CI *−*7.08 to *−*3.47), and within Dhaka division it was *−*0.09% (95% CI *−*3.99 to 3.97). The Dhaka interval is wide and does not exclude a weaker negative association there. Seven of the eight core priority domains lie in Dhaka division, so the national within-cluster estimate should not be assumed to hold inside the domains with the highest exposure. One reading, which these data cannot test, is that where exposure is high throughout a community, household resources do less to separate children’s exposure.

### 4.4 What a priority list can support

A high-prevalence domain can guide additional sampling and environmental investigation; it cannot identify the source for any child or count affected children. The list had a core that was stable across the weights and spatial structures we compared: eight domains met the 0.90 model-probability threshold for the top 15 under all four weights and all three spatial structures, and each entered the top 15 in at least 199 of 200 bootstrap replicates under both bootstrapped weights. Seven of them lie in Dhaka division—the Dhaka reporting domain, the Dhaka North and Dhaka South City Corporations, Gazipur, Munshiganj, Narayanganj and Narsingdi—and one, Chandpur, in Chattogram division. Membership at the margin changed with the weights, the spatial structure and the sample: Brahmanbaria crossed the threshold under some specifications and Kishoreganj under others, and their bootstrap frequencies were within a few Monte Carlo standard errors of 0.90. The validation showed why such margins are fragile: the model predicted held-out prevalence about as well as a direct-prevalence smoother, but both predicted lower prevalence than observed in the domains with the highest observed prevalence, partly through regression to the mean. Because burden and prevalence ranks differed, the choice between them is a policy decision that the analysis should make explicit. Like composite environmental indices (McVay et al., 2026), a ranking should be published with its sensitivity to construction choices.

A shift of the whole distribution is more consistent with exposure that reaches most children in a high-lead domain than with a few highly exposed households, and it is compatible with the common distributional shape assumed by the prevalence model. The composition of the spread did change: the total log SD did not change detectably with the domain mean, but the within-cluster log SD narrowed as the mean rose (slope *−*0.220, 95% interval *−*0.353 to *−*0.107), so in high-lead domains a larger share of the variation lay between communities, and a smaller share between neighbouring households, than in low-lead domains. This is consistent with community-level conditions, such as local sources, mattering most where exposure is highest, although larger relative assay error at low concentrations could contribute to the same pattern. If so, targeting below the domain level would have most to gain in the high-lead domains; however, as Islam (2026) found, the survey’s sample per upazila is too small to support sub-district targeting, and a denser follow-up sample in those domains would be needed.

### 4.5 Strengths and limitations

The analysis matches all 224 audited cells of the official table, keeps the design’s strata and PSUs, states the variance frame of every interval, reports the denominator and information of every model, and chooses the spatial basis rank by a diagnostic rule that does not use the wealth estimate. It has limitations. Thirty-eight per cent of selected children were not tested; weighting changed little, but in the delta-adjustment analysis selective refusal by wealth of *δ* =0.108 log units per SD would remove the within-cluster association, and the data cannot say whether refusal of that size is plausible. The laboratory method, limit of detection and quality-control results are not reported in the survey documentation. The analysis weight omits the within-household selection factor described in the report’s appendix; including it changed little. The coordinate check approximates upazila boundaries by nearest centroids, and the displacement distances are assumed. The model probabilities omit dependence between domain means and spreads and hold sampling variances fixed, and the bootstrap holds the variances fixed too. Within-cluster confounding by occupation, diet or housing cannot be excluded; as the simulation shows, it would bias the within-cluster comparison, and no geographic adjustment can remove it. Cluster fixed effects estimate a variance-weighted average slope. The data are cross-sectional and from one survey, so agreement with other same-survey analyses is reproduction within, not replication across, populations.

## 5 Conclusions

In a national biomarker survey, the scale of geographic adjustment changed the household wealth association from positive to negative: adjustment for reporting domains gave *−*2.04% per SD, against *−*4.23% within clusters, and smooth surfaces moved towards the within-cluster estimate as their basis rank increased (Spatial+ *−*0.55% at rank 20 and *−*4.05% at rank 300). High-lead domains differed mainly by a shift of the whole distribution, not by a heavier tail. Domain-level priority lists had a stable core and an uncertain margin under the weights, spatial structures and samples we compared. Surveillance reports should state the geographic scale of each comparison and publish rankings with their sensitivity to weights, spatial structure, cut-offs and sampling.

## Ethical statement

This is a secondary analysis of de-identified data from the Bangladesh MICS 2025. The survey protocol, including blood and soil specimen collection, was approved by the icddr,b Ethical Review Committee in November 2024 (PR-24113); caregivers gave written informed consent for biomarker collection and verbal consent for the interview (Bangladesh Bureau of Statistics and UNICEF Bangladesh, 2026). Access to the microdata and GPS files was granted by UNICEF MICS under its data-use terms. Under the policy of the corresponding author’s institution, this secondary analysis of de-identified survey data did not require review by an institutional review board, and none was sought.

## Acknowledgments

During the preparation of this work the authors used Claude (Anthropic; version used: Claude Opus 5.5) in order to draft and edit text, search for and check literature, and write and check the analysis and plotting code. After using this tool, the authors reviewed and edited the content as needed and take full responsibility for the content of the published article. The corresponding author checked all results and references against their sources and re-ran the code on macOS. These uses are also described in Methods.

## Author contributions

Shorful Alam: Conceptualization, Data curation, Project administration, Supervision, Software, Writing – original draft, Writing – review & editing. Md Foysal Ahmed: Methodology, Software, Formal analysis, Validation, Visualization, Data curation, Project administration, Supervision, Writing – original draft, Writing – review & editing. Nazmul Haque, A T M Shariful Alam, Md Abu Kowser, Mohammad Omar Faroque and Mirza Nazmul Hasan: Validation, Writing – review & editing.

## Data availability

The Bangladesh MICS 2025 microdata, GPS coordinates and domain boundaries are available from UNICEF MICS (mics.unicef.org) on registration and cannot be redistributed. The code-only release (analysis and verification code, aggregate outputs, run logs, a variable dictionary and instructions for obtaining the data) will be deposited in a public repository with a DOI on journal publication and is available from the corresponding author on request.

## Supplementary data

The supplement contains Supplementary Methods, the STROBE checklist (Supplementary Table S14), the automated checks (Supplementary Table S15) and the verification audit (Supplementary Table S16); in all, Supplementary Figures S1–S4 and Tables S1–S16.

