## Supplementary Material for "Geographic scale and uncertainty in childhood blood lead surveillance in Bangladesh’s 2025 Multiple Indicator Cluster Survey"


#### Contents


**Supplementary Methods** **1**

**Supplementary Figures** **6**

**Supplementary Tables** **9**


#### Supplementary Methods

**Variables and denominators.** Selection for blood collection is UF8A = 1 (the sampling protocol selected one child aged 12–59 months in each interviewed household with such a child; the released file has 17,132 selected-child records from 17,131 households); collection is LT27 = 1; a valid laboratory result is C_labresult = 1; C_Lead = 999 is a sentinel code. The household rosters of completed households list 19,821 children aged 1–4 years (sum of HH52B); the survey holds 17,132 selected-child records, and the difference of 2,689 is 1,947 other eligible children in households with more than one, plus 743 households with an eligible roster child but no selected-child record, less one household with two records (`sample_flow_roster.csv`). Wealth is the MICS asset score standardised to the household-weighted mean (0.124) and SD (1.030) of all completed households. Age enters as completed years (reference: 1 year). Maternal education has three codings for three purposes: six MICS categories (pre-primary or none, primary, lower secondary, secondary, higher secondary, higher; code 9 set to missing, 3 of the 10,622 children) in the adjusted sensitivity models (Table S3); a linear term per level (0–5) in the exposure-specific comparison of weights (Table S7c); and a numeric predictor (0–5) in the response and imputation models. Piped water is a main drinking-water source with codes 11–14 (code 96 and missing set to missing; 44 children). Among all selected children, maternal education (4), piped water (75) and finished floor (63) were median-filled for the response models, with missingness indicators, and for the covariate matrix of the imputation model, without indicators; outcome models use complete cases. The variable dictionary in the code release lists every derived variable and its source.

**Participant profile.** Table S1 gives, for each characteristic, the numbers of selected, collected and valid children, the share of selected children with a valid result weighted by the child weight (`chweight`), and the weighted composition of selected children (`chweight`) and of children with a valid result (`chblweight`). Wealth quintiles in this table are the MICS quintiles (windex5); the support diagnostics of the non-response analysis instead use unweighted fifths of the wealth score among selected children.

**Official table reconciliation.** Table S2 compares 224 audited cells of Table LT.11.1S of the survey report—28 rows in seven groupings (total, sex, residence, eight divisions, four age groups, six maternal-education groups and five wealth quintiles) and eight statistics per row (the five-category distribution, the percentage $\geq 5$ µg/dL, the arithmetic mean and the weighted number of children)—with our recomputation under the supplied blood weight and under that weight multiplied by the number of children aged 1–4 (HH52B), each normalised to the 10,661 collected samples (so the national weighted number matches by construction). The table's rows for proximity to industrial sites (assigned from the 2016–2020 Toxic Sites Identification Program database), ethnicity and missing maternal education, and its distribution-total column, were not audited. A tabulation that reproduces the published cells identifies the weight that reproduces them; it is not knowledge of the tabulation syntax used by the Bangladesh Bureau of Statistics. The official denominator includes laboratory rejects and barcode mismatches. None of the candidate definitions (unweighted 62.2%; weighted by `chweight`, 60.89%) reproduces the printed completion rate of 65.3% in Table SR.1.1.

**Weights in each analysis.** Blood lead outcomes, domain direct statistics and the targeting model use `chblweight`. The non-response models are fitted to all selected children with `chweight`; the inverse-probability weight of a tested child is `chweight` divided by its fitted probability (floored at 0.05), rescaled so that tested children sum to the `chblweight` total. In the multiplicity variant, outcomes use `chblweight` $\times$ HH52B and the response model is refitted with `chweight` $\times$ HH52B, its inverse-probability weights being rescaled to the multiplied blood-weight total; the factor is never applied twice.

**Variance frames and interval types.** (i) Regression intervals in the main text, Table 1 and Figure 2: Taylor linearisation with strata and PSUs on the PSUs that contain the analysed children (2,985 PSUs for the full sample), normal critical values, no small-sample factor. (ii) The same models on the full design frame (3,149 PSUs; zero contributions outside the analysed subpopulation): standard errors within 3% (Table S6); the residence-interaction and Dhaka analyses use this full-frame domain estimation. (iii) Rao–Wu rescaling bootstrap over the strata and tested PSUs, 200 replicates, refitting each estimator (Table S6). (iv) Rao–Wu bootstrap over the strata and tested PSUs, 300 replicates, for the sampling variances and covariances of domain direct statistics. (v) Stratified bootstrap over the strata and PSUs of all selected children, 200 replicates, refitting the targeting procedure including the non-response model. (vi) Multiple-imputation intervals: 20 imputations combined by Rubin's rules (Figure S1). (vii) Model intervals for domain prevalence: 95% intervals of 4,000 model draws; rank intervals: 90% intervals of simulated ranks.

**Fieldwork and measurement checks.** Phlebotomist teams differed within domains (permutation $p = 0.001$); because a team usually covers whole clusters, cluster fixed effects absorb its offset, but domain comparisons do not. Laboratory sample order drifted with collection date but not within clusters (0.03% per 1,000 samples, 95% CI $-1.96$ to 2.06). Interviewer effects on questionnaire exposure items were small. These null diagnostics are reported with their intervals so that their precision is visible.

**Coordinates.** The GPS readme states only that the 3,149 cluster locations were displaced at the upazila level; it gives no maximum distances. We assumed the displacement distances of Demographic and Health Surveys (Burgert et al., 2013): in each of 40 re-displacements, each point was moved by a uniform distance up to 2 km (urban), 5 km (rural) or, for 1% of rural points, 10 km, in a uniform direction. Because upazila polygons are not distributed, a draw was accepted only if it fell inside the cluster's reporting-domain polygon and kept the same nearest upazila centroid (the unweighted mean location of the upazila's sampled clusters). All 2,985 tested clusters start inside their own domain polygon, but for 476 (15.9%) the nearest centroid belongs to a different upazila from the coded one (`check09b_centroid_proxy.csv`); the rule therefore preserves an approximate, centroid-based assignment rather than true boundaries, and the check is a stress test of the released coordinates. 18.7% of draws needed at least one redraw; all points were placed.

**Basis rank.** For each rank in the grid we fitted the thin-plate smooth of wealth (the Spatial+ first stage) and of log blood lead (with wealth, age and sex), recorded the REML effective degrees of freedom of each smooth and computed the $k$-index on cluster-mean residuals with 999 permutations. The rule (smallest rank whose two smooths both pass the effective-degrees-of-freedom and $k$-index criteria) selected $k = 400$ (Table S4); Spatial+ gave $-4.05\%$ and $-4.01\%$ at ranks 300 and 350, which did not pass the rule. The simulation's smooth place surface (S1, S3, S6, S7) was generated once from a 150-function basis, so the estimators at rank 400 do not share the generating basis.

**Restricted spatial regression, Gaussian BYM model and spatial double machine learning.** These comparators are reported here rather than in the main text. Restricted spatial regression (Hanks et al., 2015; Khan and Calder, 2022) orthogonalises its spatial basis to the fixed part, which contains the linear coordinate terms, so its wealth coefficient equals that of the unpenalised regression on wealth, age, sex and linear coordinates. Linear coordinates reduced the national association from $+12.27\%$ to $+8.94\%$, which is exactly the restricted spatial regression estimate ($+8.94\%$): the restriction keeps the fixed-part association, so the attenuation from $+12.27\%$ is due to the linear coordinate terms, and Figure 2 of the main text shows the two as one row (linear coordinates). The Gaussian BYM model with structured and unstructured reporting-domain effects gave −1.79%. Spatial double machine learning (Chernozhukov et al., 2018) gave −4.10% (−5.80 to −2.36) with cluster-grouped cross-fitting, −3.52% (−5.08 to −1.92) when whole upazilas were kept in one fold and −0.52% (−2.22 to 1.21) with 100 spatial blocks (Table S5). Blocking removes information from neighbouring clusters, but it also lowered the out-of-fold $R^2$ of the outcome and exposure models (from 0.257 and 0.312 to 0.200 and 0.236), so the change may also reflect how the nuisance models generalise to unseen areas.

**Simulation design (ADEMP).** Table S8 summarises aims, data-generating mechanisms, estimands, methods and performance measures (Morris et al., 2019). The simulation kept the real design, weights, wealth, age, sex and coordinates fixed and generated log blood lead with a true within-cluster slope of −0.04 per SD plus a place effect, cluster noise and child noise calibrated to the data. Scenarios S0–S3 had no place effect, a smooth place surface, domain steps, and a smooth surface plus cluster wealth context; S4 a Gaussian-process field and a wealth-linked kernel surface, and S5 upazila steps, none of which any estimator was built from; S6 added to the S1 surface a household-level confounder correlated with wealth inside clusters ($\rho = -0.2$, effect 0.05 log units per SD); and S7 combined the S1 surface with heterogeneous slopes (−0.02 rural, −0.08 urban), for which the child-weighted average slope (−0.0376) can differ from the variance-weighted average that fixed effects target (−0.0386). We used 200 replicates for S0–S3 and 300 for S4–S7. Table S9 reports bias and coverage with their Monte Carlo standard errors (MCSE), together with the empirical SD and the ratio of the mean design SE to the empirical SD; the simulation output files also give MCSEs for the latter two. Figure S3 shows the results graphically. Spatial double machine learning was run on 20 replicates per scenario in S0–S5 only, with a lighter learner than the main analysis; the MCSEs of its coverage were 8.0, 4.9, 4.9, 6.7, 4.9 and 11.2 percentage points (S5: 50% covered), so its coverage is not interpreted. The “noise-free” coverage in notebook 10 holds each estimator’s smoothing parameter at its real-data value and plugs in the simulated mean bias and mean SE; it is an approximation for the adaptively smoothed estimators and is reported for S0 only.

**Simulation results.** Without a place effect (S0) the bias of every estimator other than spatial double machine learning was within ±0.05 percentage points (MCSE at most 0.06), and the approximate noise-free coverage of design-based intervals was 0.93 to 0.95. With a smooth place surface (S1), distance splines and domain fixed effects had biases of +2.41 and +0.95 percentage points, against +0.13 and −0.06 for the thin-plate and Spatial+ estimators at rank 400; with domain steps (S2), the bias of domain fixed effects was +0.11. When place acted through cluster wealth context (S3), the bias of cluster fixed effects was +0.02, against +2.36 for upazila fixed effects. Upazila steps (S5) gave biases of +3.08, +1.80 and +1.43 percentage points for the domain, thin-plate and Spatial+ estimators, and −0.07 and −0.02 for upazila and cluster fixed effects. Across S0–S5 the bias of cluster fixed effects ranged from −0.06 to +0.13 percentage points (MCSE at most 0.06). A household-level confounder inside clusters (S6) biased the within-cluster estimate by −1.78 percentage points (MCSE 0.05; coverage 45.3%), close to the omitted-variable prediction of −1.70; estimators that mix within- and between-place contrasts were biased in either direction because the place surface and the household confounder pushed them in opposite directions (upazila fixed effects −0.96; domain fixed effects +0.07, where the two errors happened to cancel), so no geographic adjustment removed the confounder. With heterogeneous slopes (S7), the bias of cluster fixed effects relative to the child-weighted average slope was +0.013 percentage points (MCSE 0.05; coverage 94.3%), because in this design the variance-weighted average they target is close to it. For all estimators other than spatial double machine learning, MCSEs were at most 0.17 percentage points for bias and 3.4 points for coverage; for spatial double machine learning, with 20 replicates, coverage MCSEs reached 11.2 points (S5).

**Domain models.** The BYM2 structure uses the scaled ICAR generalised inverse of the queen-contiguity graph of the 67 domains (157 edges). Leave-one-out refits restrict this covariance to the 66 training domains without re-scaling. The four-nearest-neighbour alternative links each domain to the four domains whose mean tested-child locations are nearest (coordinates projected to kilometres with longitude scaled by $\cos 23.7^\circ$), made symmetric (164 edges, one connected component); the third structure has independent domain effects. Each structure was crossed with the four weights, and each fit re-estimated the variance and mixing parameters (Table S10). The mean and spread models each give 4,000 joint draws that preserve between-domain covariance; the spread model conditions on the smoothed mean as a plug-in, the draws do not carry dependence between mean and spread, the standardised shape is held fixed within a fit and domain sampling variances are held at their estimated values. The model probabilities in the main text are conditional on these assumptions.

**Prevalence validation.** Each held-out domain's prevalence was predicted from the other 66 domains and compared with its direct estimate. Predictions were turned into predictive distributions of the observed direct prevalence by a binomial count with effective sample size $n/d$ (Table S12), where $n$ is the number of tested children and $d$ the median across domains of the bootstrap design effect of direct prevalence (1.33 at $\geq 5$ and 1.02 at $\geq 10$ µg/dL); a variant with domain-specific design effects is in `p3_11f2_prevalence_validation_summary.csv`. The model approximates the weighted direct prevalence by $k/m$, where $m$ is the rounded effective sample size. We randomised the PIT at jumps of the predictive distribution. When the observed weighted proportion lies between support points, the two bounding CDF values coincide. The outcome models are refitted on 66 domains in each fold, but $d$ is estimated across all 67 domains before the fold loop and is therefore shared calibration information. In a sensitivity analysis (`p3_11f3_fold_deff_sensitivity.csv`), $d$ was re-estimated in each fold as the median over the 66 training domains, ranging over 1.334 to 1.335 at $\geq 5$ and 1.015 to 1.024 at $\geq 10$ µg/dL. Both versions were scored with the same uniform draws (common random numbers). Across all 67 domains, the largest change in mean CRPS was 0.00033 percentage points. In the threshold-specific upper fifth, the largest change was 0.00133 points, for the distributional model at $\geq 10$ µg/dL. At $\geq 5$ µg/dL coverage was unchanged: 60/67 and 59/67 for the distributional model and the smoother. At $\geq 10$ µg/dL the distributional model covered 55/67 domains (upper fifth 8/14) with the fold-specific $d$, against 56/67 (9/14) with the pooled $d$; the smoother covered 61/67 (12/14) under both. These paired counts come from different Monte Carlo draws from those in Table S12, which is why the smoother covers 61/67 here and 59/67 there. A Gaussian approximation, kept as a sensitivity analysis (labelled ‘earlier’ in the code outputs), added Gaussian sampling noise on the probability scale to the distributional model's predictions and logit-normal noise to the smoother's; it placed central 90% limits outside $[0, 1]$ for 27 of 67 domains at $\geq 10$ and 1 at $\geq 5$ µg/dL, and could not represent the three observed zeros at $\geq 10$ µg/dL. Upper-tail summaries use the 14 domains with the highest direct prevalence at the same threshold; for $\geq 10$ µg/dL the table also reports the subset defined at $\geq 5$ µg/dL, for comparison. Selecting domains on the observed outcome favours negative prediction errors through regression to the mean, so these subset comparisons are descriptive.

**Survey bootstrap of the targeting procedure.** Each of the 200 replicates reweights the strata and PSUs of all selected children (Rao–Wu multipliers), recomputes the domain statistics, refits both Fay–Herriot models and the shape and, for the response-weighted version, the non-response model, holds domain sampling variances at their full-sample values, ranks the replicate's mean predicted prevalence and records which domains enter the top 10, 15 and 20. It was run for the supplied and model-A weights with the queen graph. The Monte Carlo SE of a selection frequency $p$ is $\sqrt{p(1-p)/200}$, 0.021 at $p = 0.90$. Near the cut-off, Kishoreganj entered the top 15 in 188/200 replicates under the supplied weight and 184/200 under the response weight (model probabilities 0.888 and 0.869), and Brahmanbaria in 183/200 and 168/200 (model probabilities 0.921 and 0.839).

**Verification and run logs.** `tools/manuscript_numbers.py` writes every placeholder number into the LaTeX sources from the code outputs (`fill`), re-reads the generated LaTeX sources and compares each tagged value with the formatted output it came from (`verify`; Table S16), and runs the automated checks of displays and decisions in Table S15. The checks recompute the Figure 4 direct-estimate intervals (direct $\pm 1.96$ SE, both endpoints, by domain, all finite) and re-rank the direct prevalences to check every upper-tail flag in each of the six method $\times$ observation-model fits over the full roster of 67 domains. `verify` then runs five negative controls on altered copies and must reject each one: the $\geq 5$-defined top 14 substituted for the $\geq 10$ set, a doubled plotted direct SE, a blank plotted direct SE, one correct $\geq 10$ flag cleared in a single fit, and a changed number in the abstract (last rows of Table S15). `tools/negative_control_tests.py` repeats the four data corruptions on disposable copies and requires `verify` to exit 0 on the clean copy and 1 on each corrupted copy. A separate `ready` step scans the compiled PDF text for draft markers, empty declaration fields and, in the anonymous version, author names. It exits with an error if a template or placeholder is missing, a value differs or a check fails. Numbers quoted from other sources (for example the official report's printed values and published coefficients), caption wording, graph assumptions and subgroup definitions are outside this check and were checked by reading. The archival run (`run_all.py -cold-run`) disabled every cache in notebooks 08–10; its log folder (`outputs/logs/run_<date>_cold/`) holds the software environment and package versions, SHA-256 checksums of inputs, code and outputs, each notebook's status and run time, every cache decision, and every comparison with the earlier R/Stan reference tables, which are previously produced summaries rather than a re-run of the Stan models. That historical manifest is left unchanged. Later changes are recorded in a separate checksum manifest (`outputs/logs/post_run_manifest.json`): the verification utilities, the notebook cells added for the fold-specific sensitivity, figure layout changes (Figure 1 labels, the Figure 2 row label, Figure 4 column headers, the domain-map key panels; plotted data unchanged), the main-text map of Figure 5, drawn from the stored targeting outputs, overview text in notebooks 02 and 05, and the recheck results. The changed notebook 11 regenerated the stored validation outputs byte for byte.

### Supplementary Figures

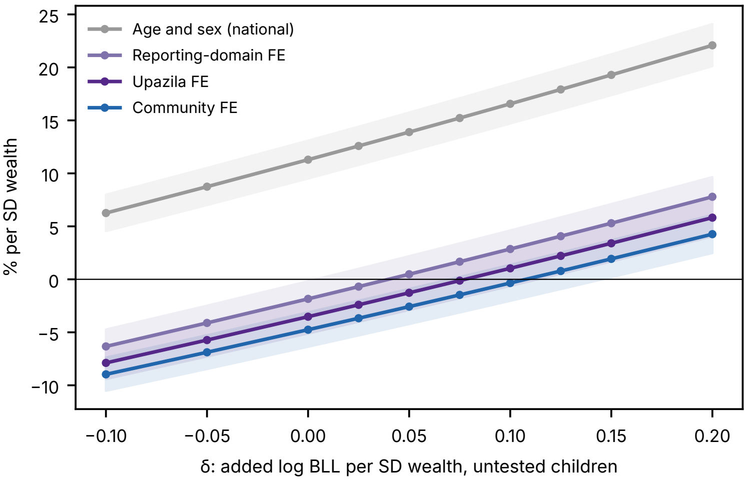


Figure S1: Delta-adjustment (tipping-point) analysis for selective blood refusal: estimates and 95% intervals combined over 20 imputations by Rubin's rules, by the scale of geographic adjustment. The crossings depend on the imputation model.

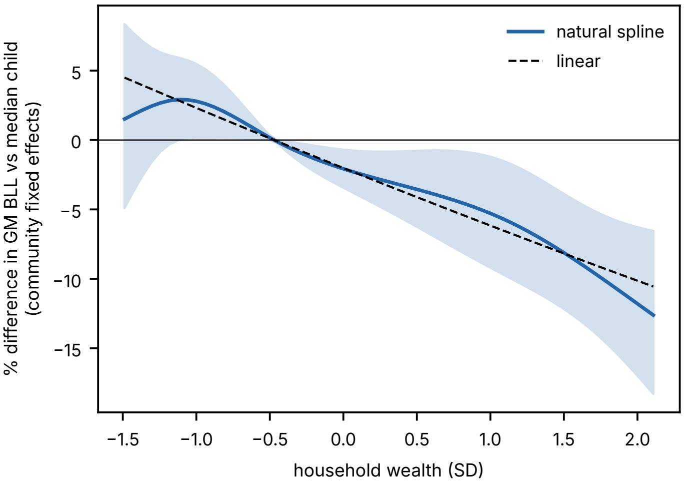


Figure S2: Within-cluster association of household wealth with blood lead: natural cubic spline (interior knots at the 10th, 50th and 90th percentiles of tested children's wealth, boundary knots at the 1st and 99th) in a model with cluster fixed effects, age and sex, shown relative to the median child with pointwise 95% design-based intervals (analytic subset); dashed: linear fit. The linear model is nested in the spline model; a design-based Wald test that the three non-linear terms are zero gave $\chi^2_3 = 1.74$ ($p = 0.63$).

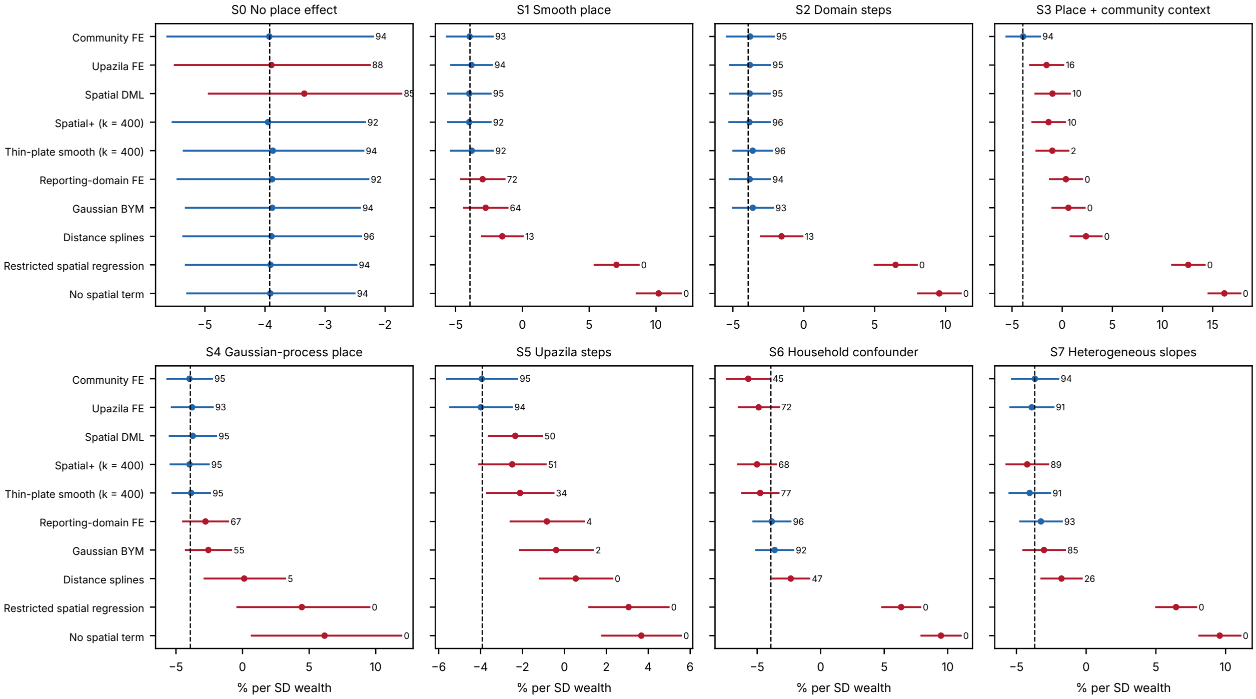



Figure S3: Simulation results for all estimators and scenarios: mean estimate $\pm 1.96$ empirical SD; labels give coverage of 95% intervals (%); dashed line: truth (in S7, the child-weighted average slope). Spatial double machine learning: 20 replicates (S0–S5), coverage MCSE up to 11.2 percentage points.

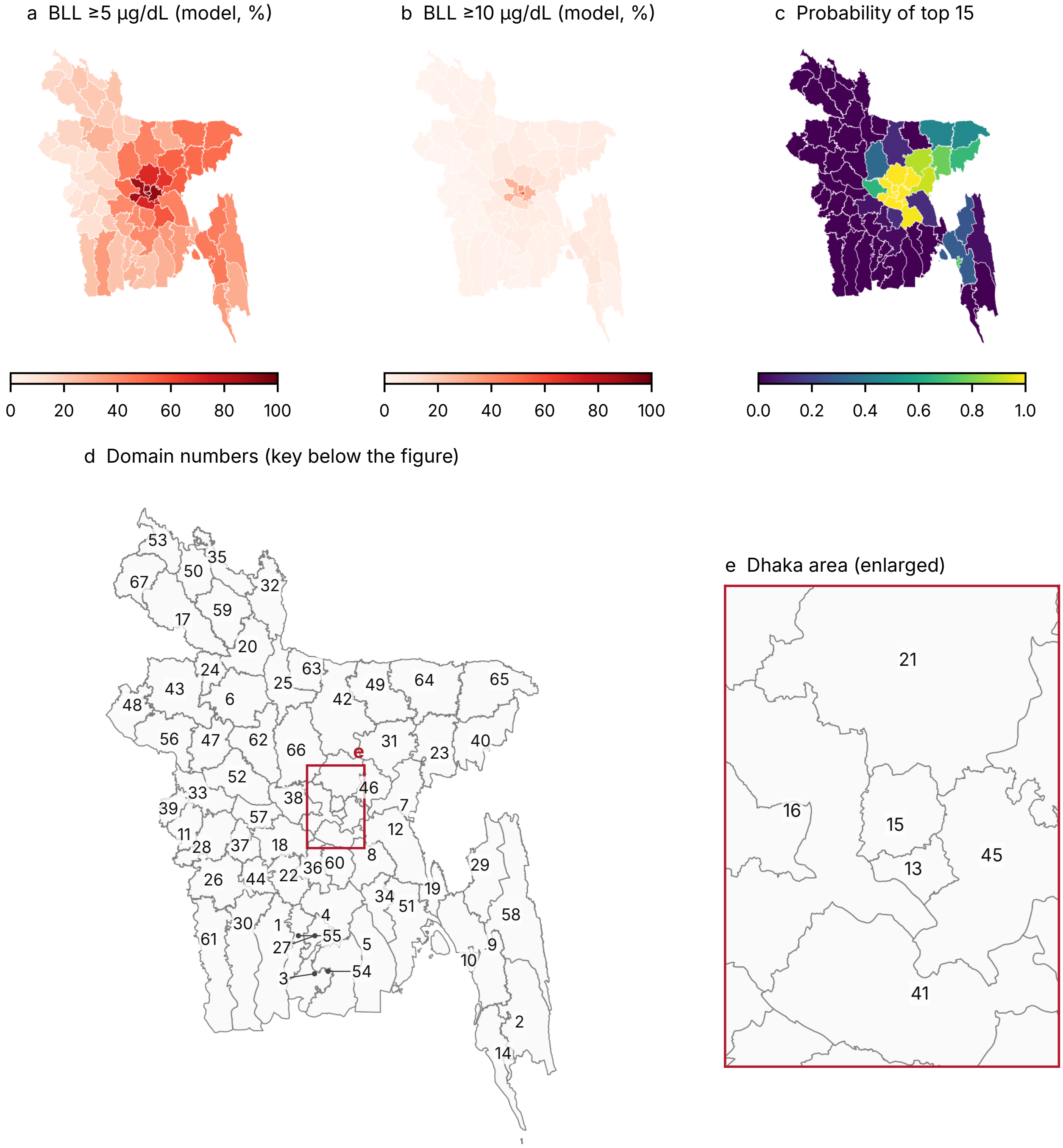


Figure S4: Modelled prevalence of blood lead ≥5 and ≥10 µg/dL (common 0–100% scale) and the model probability of being among the 15 highest domains (0–1 scale), supplied weight and queen graph (a–c). Panel d numbers the 67 reporting domains in order of domain code; the small domains around Dhaka are numbered in the enlarged panel e, whose extent is outlined in d (key below; also `figS1_domain_key.csv` in the code outputs). Panels a and c show the same quantities as Figure 5 of the main text, without its outlines of the core domains.

**Key to the domain numbers.** 1 Bagerhat; 2 Bandarban; 3 Barguna; 4 Barishal; 5 Bhola; 6 Bogura; 7 Brahmanbaria; 8 Chandpur; 9 Chattogram; 10 Chattogram City Corporation; 11 Chuadanga; 12 Cumilla; 13 Dhaka South City Corporation; 14 Cox's Bazar; 15 Dhaka North City Corporation; 16 Dhaka; 17 Dinajpur; 18 Faridpur; 19 Feni; 20 Gaibandha; 21 Gazipur; 22 Gopalganj; 23 Habiganj; 24 Joypurhat; 25 Jamalpur; 26 Jashore; 27 Jhalokati; 28 Jhenaidah; 29 Khagrachhari; 30 Khulna; 31 Kishoreganj; 32 Kurigram; 33 Kushtia; 34 Lakshmipur; 35 Lalmonirhat; 36 Madaripur; 37 Magura; 38 Manikganj; 39 Meherpur; 40 Moulvibazar; 41 Munshiganj; 42 Mymensingh; 43 Naogaon; 44 Narail; 45 Narayanganj; 46 Narsingdi; 47 Natore; 48 Chapainababganj; 49 Netrakona; 50 Nilphamari; 51 Noakhali; 52 Pabna; 53 Panchagarh; 54 Patuakhali; 55 Pirojpur; 56 Rajshahi; 57 Rajbari; 58 Rangamati; 59 Rangpur; 60 Shariatpur; 61 Satkhira; 62 Sirajganj; 63 Sherpur; 64 Sunamganj; 65 Sylhet; 66 Tangail; 67 Thakurgaon.

### Supplementary Tables

Table S1: Participant profile (STROBE item 14): selected children (UF8A = 1), children with blood collected (LT27 = 1) and children with a valid result, by characteristic. Valid share: percentage of selected children with a valid result, weighted by `chweight`. Composition: weighted percentage distribution of selected children (`chweight`) and of children with a valid result (`chblweight`). Wealth quintile: MICS windex5.

| | | Children ($n$) | | | Valid share | Composition (%) | |
|---|---|---|---|---|---|---|---|
| Characteristic | Level | Selected | Collected | Valid | (%, weighted) | Selected | Valid |
| All | All | 17,132 | 10,661 | 10,622 | 60.6 | 100.0 | 100.0 |
| Sex | Male | 8,885 | 5,589 | 5,574 | 61.2 | 52.0 | 52.5 |
| | Female | 8,247 | 5,072 | 5,048 | 60.0 | 48.0 | 47.5 |
| Age (months) | 12-23 | 4,059 | 2,033 | 2,020 | 48.4 | 24.0 | 19.0 |
| | 24-35 | 4,437 | 2,735 | 2,724 | 60.5 | 26.1 | 26.1 |
| | 36-47 | 4,446 | 2,942 | 2,935 | 63.7 | 25.6 | 26.9 |
| | 48-59 | 4,190 | 2,951 | 2,943 | 69.7 | 24.2 | 28.0 |
| Residence | Urban | 4,643 | 2,654 | 2,640 | 55.9 | 29.2 | 29.3 |
| | Rural | 12,489 | 8,007 | 7,982 | 62.6 | 70.8 | 70.7 |
| Division | Barishal | 1,444 | 1,089 | 1,088 | 75.5 | 5.3 | 5.2 |
| | Chattogram | 3,692 | 2,131 | 2,120 | 55.6 | 22.9 | 23.1 |
| | Dhaka | 3,616 | 1,799 | 1,790 | 50.9 | 24.2 | 24.2 |
| | Khulna | 2,342 | 1,619 | 1,615 | 67.8 | 10.7 | 10.4 |
| | Mymensingh | 1,059 | 659 | 658 | 61.4 | 8.4 | 8.2 |
| | Rajshahi | 1,727 | 1,153 | 1,148 | 66.6 | 11.6 | 11.4 |
| | Rangpur | 2,126 | 1,529 | 1,524 | 72.1 | 11.0 | 11.3 |
| | Sylhet | 1,126 | 682 | 679 | 59.9 | 6.0 | 6.4 |
| Wealth quintile (MICS) | Poorest | 4,094 | 2,831 | 2,823 | 68.9 | 20.8 | 22.2 |
| | Second | 3,695 | 2,516 | 2,506 | 67.1 | 20.0 | 21.5 |
| | Middle | 3,401 | 2,151 | 2,144 | 62.2 | 19.8 | 20.2 |
| | Fourth | 3,166 | 1,865 | 1,860 | 56.9 | 20.4 | 19.8 |
| | Richest | 2,768 | 1,298 | 1,289 | 47.2 | 19.0 | 16.3 |
| Mother's education | Pre-primary or none | 1,152 | 755 | 750 | 65.2 | 6.5 | 7.1 |
| | Primary | 3,163 | 2,053 | 2,049 | 63.9 | 18.2 | 19.5 |
| | Lower secondary | 4,407 | 2,862 | 2,853 | 63.7 | 25.6 | 26.8 |
| | Secondary | 4,692 | 2,940 | 2,926 | 60.6 | 27.8 | 27.7 |
| | Higher secondary | 2,070 | 1,174 | 1,171 | 54.4 | 12.0 | 10.6 |
| | Higher | 1,644 | 874 | 870 | 51.1 | 9.9 | 8.3 |
| | Missing | 4 | 3 | 3 | 85.6 | 0.0 | 0.1 |

Table S2: Reproduction of the official Table LT.11.1S: audited cells matched to the printed decimal, by statistic and weight (28 rows in seven groupings × eight statistics = 224 cells). Not audited: the rows for proximity to industrial sites, ethnicity and missing maternal education, and the distribution-total column. The national weighted number matches by construction.

| Statistic | Supplied blood weight | Blood weight × HH52B |
|---|---|---|
| % ≥5 µg/dL | 28/28 | 4/28 |
| Mean (µg/dL) | 28/28 | 4/28 |
| Weighted $n$ | 28/28 | 1/28 |
| % <3.5 | 28/28 | 2/28 |
| % 3.5–4.99 | 28/28 | 1/28 |
| % 5.0–9.99 | 28/28 | 1/28 |
| % ≥10 | 28/28 | 2/28 |
| % lab reject | 28/28 | 23/28 |
| All cells | 224/224 | 38/224 |

Table S3: Sensitivity analyses for the within-cluster association (cluster fixed effects; % per SD for log blood lead, percentage points per SD for blood lead $\geq 5$ µg/dL; design-based 95% CI on the analytic subset unless stated). Each adjusted model is compared with the age- and sex-only model on the same children; maternal education enters as six categories. Residence and Dhaka analyses use full-frame domain estimation.

| Sample or set | Adjustment or analysis | $N$ | Log BLL, % (95% CI) | $\geq 5$ µg/dL, pp (95% CI) |
| --- | --- | ---: | --- | --- |
| Primary sample | age and sex | 10,622 | −4.23 (−5.87, −2.57) | −3.11 (−4.93, −1.29) |
| Maternal-education subset | age and sex | 10,619 | −4.24 (−5.87, −2.57) | −3.11 (−4.93, −1.29) |
| Maternal-education subset | + maternal education (categorical) | 10,619 | −2.69 (−4.51, −0.84) | −1.52 (−3.53, 0.49) |
| Piped-water subset | age and sex | 10,578 | −4.24 (−5.88, −2.57) | −3.08 (−4.91, −1.25) |
| Piped-water subset | + piped water | 10,578 | −4.35 (−6.05, −2.61) | −3.09 (−4.94, −1.25) |
| Both-covariate subset | age and sex | 10,575 | −4.25 (−5.89, −2.58) | −3.08 (−4.91, −1.25) |
| Both-covariate subset | + both | 10,575 | −2.78 (−4.66, −0.86) | −1.48 (−3.52, 0.56) |
| Residence and Dhaka | Rural slope | 10,622 | −4.42 (−6.37, −2.43) | −2.44 (−4.62, −0.26) |
| Residence and Dhaka | Urban slope | 10,622 | −3.82 (−6.77, −0.78) | −4.59 (−7.87, −1.31) |
| Residence and Dhaka | Urban minus rural | 10,622 | 0.63 (−3.06, 4.46) | −2.15 (−6.08, 1.79) |
| Residence and Dhaka | Leave out Dhaka division | 8,832 | −5.29 (−7.08, −3.47) | −3.35 (−5.39, −1.31) |
| Residence and Dhaka | Dhaka division only | 1,790 | −0.09 (−3.99, 3.97) | −2.28 (−6.27, 1.71) |
| Residence and Dhaka | Leave out the three Dhaka domains (Dhaka district, Dhaka North and South City Corporations) | 10,321 | −4.38 (−6.05, −2.68) | −3.16 (−5.04, −1.27) |
| Weights | Blood weight × eligible children | 10,622 | −4.20 (−5.90, −2.48) | −3.03 (−4.93, −1.12) |
| Weights | Response weight, model A | 10,622 | −4.29 (−5.91, −2.64) | −3.13 (−4.97, −1.30) |

Table S4: Choice of thin-plate basis rank. Effective degrees of freedom of the wealth and outcome smooths, $k$-index (permutation $p$) of cluster-mean residuals, and the resulting wealth estimates (% per SD). *Selected by the rule (edf $\leq 0.8(k-1)$ and $p \geq 0.05$ for both smooths).

| $k$ | edf wealth | edf outcome | $k$-index wealth | $k$-index outcome | Thin-plate | Spatial+ | gSEM |
| --- | ---: | ---: | --- | --- | ---: | ---: | ---: |
| 20 | 18.8 | 18.7 | 0.650 (0.001) | 0.800 (0.001) | −0.45 | −0.55 | −0.55 |
| 50 | 46.8 | 44.8 | 0.791 (0.001) | 0.833 (0.001) | −2.33 | −2.55 | −2.55 |
| 100 | 86.3 | 81.8 | 0.834 (0.001) | 0.868 (0.001) | −2.93 | −3.19 | −3.18 |
| 150 | 122.0 | 114.9 | 0.868 (0.001) | 0.894 (0.001) | −3.14 | −3.38 | −3.37 |
| 200 | 155.9 | 141.4 | 0.901 (0.001) | 0.912 (0.002) | −3.36 | −3.69 | −3.67 |
| 250 | 182.6 | 167.7 | 0.919 (0.002) | 0.927 (0.005) | −3.59 | −3.97 | −3.95 |
| 300 | 208.2 | 191.7 | 0.938 (0.008) | 0.943 (0.030) | −3.66 | −4.05 | −4.02 |
| 350 | 231.1 | 214.4 | 0.954 (0.044) | 0.957 (0.067) | −3.67 | −4.01 | −3.98 |
| 400* | 251.4 | 228.1 | 0.965 (0.082) | 0.961 (0.096) | −3.72 | −4.09 | −4.05 |
| 500 | 290.6 | 257.6 | 0.988 (0.339) | 0.976 (0.197) | −3.83 | −4.25 | −4.21 |

Table S5: Spatial double machine learning for household wealth (% per SD, 95% CI) with three sets of place features (P1 coordinates; P2 + distances to cities and urban residence; P3 + domain), cluster-grouped five-fold cross-fitting (3 repetitions, median aggregation), and two spatially blocked sensitivities; out-of-fold $R^2$ of the outcome and exposure nuisance models. Blocking changes both the information borrowed from neighbouring clusters and the nuisance models’ out-of-fold prediction.

| Features | Folds | Weight | % per SD (95% CI) | $R^2$ outcome | $R^2$ exposure |
| --- | --- | --- | ---: | ---: | ---: |
| P1 coordinates | PSU-grouped | blood | −3.59 (−5.12, −2.03) | 0.253 | 0.294 |
| P2 + distances | PSU-grouped | blood | −4.10 (−5.80, −2.36) | 0.257 | 0.312 |
| P3 + admin units | PSU-grouped | blood | −4.05 (−5.81, −2.25) | 0.258 | 0.302 |
| P3 + admin units | PSU-grouped | response (A) | −3.99 (−5.59, −2.37) | 0.259 | 0.306 |
| P1 coordinates | upazila-grouped | blood | −2.75 (−4.36, −1.12) | 0.224 | 0.257 |
| P2 + distances | upazila-grouped | blood | −3.52 (−5.08, −1.92) | 0.232 | 0.284 |
| P1 coordinates | 100 spatial blocks | blood | 0.98 (−0.71, 2.71) | 0.188 | 0.192 |
| P2 + distances | 100 spatial blocks | blood | −0.52 (−2.22, 1.21) | 0.200 | 0.236 |

Table S6: Variance frames for the main estimators: estimate (% per SD); standard error of the log-scale coefficient (×100) from Taylor linearisation on the analytic subset (tested PSUs; as in Table 1) and on the full design frame of 3,149 PSUs (fixed-effects rungs); Rao–Wu bootstrap SE (200 replicates over the strata and tested PSUs, refitting every stage including both Spatial+ stages and the smoothing parameters); ratio of bootstrap to analytic-subset SE; the two 95% intervals; and the CR1 factor that could be applied to absorbed fixed effects (not applied in the main text).

| Estimator | % per SD | SE subset | SE full frame | SE boot | Ratio | Linearisation CI | Bootstrap CI | CR1 |
|---|---:|---:|---:|---:|---:|---|---|---:|
| No spatial term | 12.27 | 0.822 | 0.842 | 0.794 | 0.96 | (10.47, 14.09) | (10.55, 14.02) | 1.0000 |
| Division FE | 4.42 | 0.796 | 0.800 | 0.778 | 0.98 | (2.80, 6.06) | (2.93, 5.95) | 1.0006 |
| Reporting-domain FE | −2.04 | 0.800 | 0.800 | 0.771 | 0.96 | (−3.56, −0.49) | (−3.60, −0.71) | 1.0034 |
| Thin-plate smooth ($k = 400$) | −3.72 | 0.721 | – | 0.712 | 0.99 | (−5.07, −2.34) | (−5.27, −2.66) | 1.0000 |
| Spatial+ ($k = 400$) | −4.09 | 0.740 | – | 0.731 | 0.99 | (−5.47, −2.69) | (−5.52, −2.92) | 1.0000 |
| Upazila FE | −3.81 | 0.719 | 0.719 | 0.744 | 1.03 | (−5.15, −2.44) | (−4.98, −2.28) | 1.0265 |
| Community FE | −4.23 | 0.878 | 0.878 | 0.863 | 0.98 | (−5.87, −2.57) | (−5.72, −2.51) | 1.0000 |

Table S7: Non-response weights. (a) Weight distribution among the 10,622 tested children (weights scaled to mean 1): 1st, 50th and 99th percentiles, maximum/median, Kish design effect and effective sample size. (b) Standardised differences between tested children (re-weighted) and all selected children (child weight). (c) Wealth (per SD), education (per level, 0–5) and piped-water estimates (% difference in geometric-mean blood lead) under the blood weight and response weight A, their difference (points on the same geometric-mean % scale, not prevalence) and the multiplicity-adjusted blood weight.

(a) Weights

| Weight | 1st pct | Median | 99th pct | Max/median | Kish deff | ESS |
|---|---:|---:|---:|---:|---:|---:|
| Blood weight (supplied) | 0.10 | 0.81 | 3.44 | 5.8 | 1.50 | 7,099 |
| Blood weight × eligible children | 0.09 | 0.77 | 4.03 | 16.7 | 1.67 | 6,363 |
| Response weight, model A | 0.10 | 0.80 | 3.64 | 9.8 | 1.57 | 6,767 |
| Response weight, model B | 0.10 | 0.80 | 3.68 | 17.4 | 1.62 | 6,570 |
| Response weight A × eligible children | 0.09 | 0.77 | 4.27 | 31.5 | 1.75 | 6,058 |

(b) Balance (standardised difference)

| Covariate | Blood weight | Response A | Response B | Blood × elig. | Response A × elig. |
|---|---:|---:|---:|---:|---:|
| age (years) | 0.127 | 0.003 | 0.006 | 0.138 | 0.003 |
| female | −0.011 | 0.003 | 0.004 | −0.010 | 0.004 |
| urban | 0.001 | −0.005 | −0.003 | 0.002 | −0.005 |
| wealth (SD) | −0.087 | 0.000 | 0.002 | −0.085 | 0.001 |
| community wealth | −0.045 | −0.002 | −0.001 | −0.041 | −0.001 |
| mother's education | −0.075 | 0.001 | 0.000 | −0.078 | 0.000 |
| piped water | −0.022 | 0.002 | 0.002 | −0.020 | 0.003 |
| km to Dhaka | 0.019 | −0.001 | −0.001 | 0.017 | −0.001 |
| km to other city | 0.003 | 0.002 | 0.004 | −0.001 | 0.000 |

(c) Exposure-specific changes

| Exposure | Comparison | Blood | Response A | Difference | Blood × elig. |
|---|---|---:|---:|---:|---:|
| Wealth (per SD) | National | 12.27 | 11.76 | −0.51 | 11.81 |
| | Division FE | 4.42 | 3.93 | −0.49 | 4.39 |
| | Distance splines | −0.55 | −0.63 | −0.08 | −0.44 |
| | Domain FE | −2.04 | −2.09 | −0.05 | −1.98 |
| | Upazila FE | −3.81 | −3.86 | −0.05 | −3.88 |
| | Community FE | −4.23 | −4.29 | −0.06 | −4.20 |
| Mother's education (per level) | National | −3.75 | −3.51 | +0.25 | −3.85 |
| | Division FE | −3.17 | −3.20 | −0.03 | −3.27 |
| | Distance splines | −4.29 | −4.27 | +0.02 | −4.34 |
| | Domain FE | −3.74 | −3.80 | −0.07 | −3.84 |
| | Upazila FE | −3.43 | −3.49 | −0.06 | −3.57 |
| | Community FE | −2.55 | −2.64 | −0.09 | −2.62 |
| Piped water | National | 41.01 | 39.48 | −1.53 | 40.41 |
| | Division FE | 21.87 | 20.53 | −1.34 | 22.24 |
| | Distance splines | 8.43 | 8.27 | −0.16 | 8.79 |
| | Domain FE | 7.68 | 7.11 | −0.57 | 8.63 |
| | Upazila FE | 3.12 | 2.78 | −0.34 | 4.26 |
| | Community FE | −1.04 | −2.03 | −0.98 | −0.19 |

Table S8: Simulation design following ADEMP (Morris et al., 2019).

| Item | Specification |
| --- | --- |
| Aims | Assess bias, precision and interval coverage of estimators of the household wealth association with log BLL when place-level factors are correlated with wealth, and identify where the within-community comparison fails. |
| Data-generating mechanisms | Real design held fixed (10,622 children, weights, strata, PSUs, wealth, age, sex, displaced coordinates). y = $\theta$*wealth + age/sex effects + place effect + community N(0, $\sigma_u{}^2$) + child N(0, $\sigma_e{}^2$), $\theta$ = -0.04, $\sigma_e$ = 0.416, $\sigma_u$ = 0.212. S0 none; S1 smooth place surface (Spatial+ fit, 150-function basis); S2 domain means of S1; S3 S1 + community wealth context (0.10 per SD); S4 Gaussian-process field (exponential, 60 km) + 25-km kernel smooth of community wealth; S5 upazila steps (0.12 x upazila mean wealth + N(0, $0.15^2$)); S6 S1 + household confounder U = -0.2 x standardised within-community wealth + noise, effect 0.05; S7 S1 + slopes -0.02 (rural), -0.08 (urban). |
| Estimands | $\theta$ = -0.04 (log GM BLL per SD wealth) in S0-S6; in S7 the child-weighted population-average slope (-0.0376); the community fixed-effects target (variance-weighted average) is -0.0386. |
| Methods | No spatial term; restricted spatial regression; distance splines; Gaussian BYM; domain, upazila and community fixed effects; thin-plate smooth and Spatial+ (basis rank 400, REML); spatial double ML (coordinates; 20 replicates in S0-S5 only, one repetition, lighter learner than notebook 08). |
| Performance measures | Bias (percentage points on the % scale), empirical SD, mean design SE / empirical SD, coverage of 95% intervals, RMSE; Monte Carlo SEs for bias, empirical SD, SE ratio and coverage (Morris et al. 2019). 200 replicates (S0-S3) and 300 (S4-S7). |
| Monte Carlo precision by scenario | S0: 200 replicates, bias MCSE at most 0.06 pp, coverage MCSE at most 2.3 pp (spatial DML: 20 replicates, coverage MCSE 8.0 pp); S1: 200 replicates, bias MCSE at most 0.06 pp, coverage MCSE at most 3.4 pp (spatial DML: 20 replicates, coverage MCSE 4.9 pp); S2: 200 replicates, bias MCSE at most 0.06 pp, coverage MCSE at most 2.4 pp (spatial DML: 20 replicates, coverage MCSE 4.9 pp); S3: 200 replicates, bias MCSE at most 0.06 pp, coverage MCSE at most 2.6 pp (spatial DML: 20 replicates, coverage MCSE 6.7 pp); S4: 300 replicates, bias MCSE at most 0.17 pp, coverage MCSE at most 2.9 pp (spatial DML: 20 replicates, coverage MCSE 4.9 pp); S5: 300 replicates, bias MCSE at most 0.06 pp, coverage MCSE at most 2.9 pp (spatial DML: 20 replicates, coverage MCSE 11.2 pp); S6: 300 replicates, bias MCSE at most 0.05 pp, coverage MCSE at most 2.9 pp; S7: 300 replicates, bias MCSE at most 0.05 pp, coverage MCSE at most 2.5 pp. |

Table S9: Simulation, full results: bias in percentage points on the % per SD scale (Monte Carlo SE), empirical SD of the log-scale estimate (×100), mean design SE / empirical SD, and coverage of 95% intervals (%, Monte Carlo SE). Bias on the percentage scale is $100[\exp(\text{mean estimated log slope}) - \exp(\text{true log slope})]$; the truth is −3.92% per SD in S0–S6, and in S7 the bias is measured against the child-weighted average slope. S0 none; S1 smooth place; S2 domain steps; S3 smooth place + cluster wealth context; S4 Gaussian-process place; S5 upazila steps; S6 within-cluster household confounder; S7 heterogeneous slopes. 200 replicates (S0–S3) and 300 (S4–S7); spatial DML: 20 replicates per scenario (S0–S5).

| Scen. | Estimator | Reps | Bias (MCSE) | Emp. SD | SE ratio | Coverage (MCSE) |
| --- | --- | --- | --- | --- | --- | --- |
| S0 | Community FE | 200 | −0.01 (0.06) | 0.91 | 0.97 | 94.5 (1.6) |
| S0 | Distance splines | 200 | +0.03 (0.05) | 0.79 | 0.94 | 95.5 (1.5) |
| S0 | Reporting-domain FE | 200 | +0.04 (0.06) | 0.84 | 0.89 | 92.0 (1.9) |
| S0 | Gaussian BYM | 200 | +0.04 (0.05) | 0.77 | 0.91 | 94.0 (1.7) |
| S0 | No spatial term | 200 | +0.01 (0.05) | 0.74 | 0.95 | 94.5 (1.6) |
| S0 | Restricted spatial regression | 200 | +0.01 (0.05) | 0.75 | 0.93 | 94.5 (1.6) |
| S0 | Spatial DML | 20 | +0.58 (0.18) | 0.85 | 0.94 | 85.0 (8.0) |
| S0 | Thin-plate smooth ($k = 400$) | 200 | +0.05 (0.05) | 0.79 | 0.90 | 93.5 (1.7) |
| S0 | Spatial+ ($k = 400$) | 200 | −0.03 (0.06) | 0.85 | 0.90 | 92.0 (1.9) |
| S0 | Upazila FE | 200 | +0.03 (0.06) | 0.86 | 0.86 | 88.5 (2.3) |
| S1 | Community FE | 200 | −0.02 (0.06) | 0.91 | 0.97 | 93.0 (1.8) |
| S1 | Distance splines | 200 | +2.41 (0.05) | 0.79 | 1.00 | 13.0 (2.4) |
| S1 | Reporting-domain FE | 200 | +0.95 (0.06) | 0.86 | 0.91 | 72.5 (3.2) |
| S1 | Gaussian BYM | 200 | +1.17 (0.06) | 0.85 | 0.91 | 63.5 (3.4) |
| S1 | No spatial term | 200 | +14.12 (0.06) | 0.77 | 1.07 | 0.0 (0.0) |
| S1 | Restricted spatial regression | 200 | +10.96 (0.06) | 0.79 | 0.87 | 0.0 (0.0) |
| S1 | Spatial DML | 20 | −0.06 (0.18) | 0.85 | 0.94 | 95.0 (4.9) |
| S1 | Thin-plate smooth ($k = 400$) | 200 | +0.13 (0.06) | 0.83 | 0.87 | 91.5 (2.0) |
| S1 | Spatial+ ($k = 400$) | 200 | −0.06 (0.06) | 0.84 | 0.89 | 92.0 (1.9) |
| S1 | Upazila FE | 200 | +0.12 (0.06) | 0.81 | 0.92 | 93.5 (1.7) |
| S2 | Community FE | 200 | +0.13 (0.06) | 0.88 | 1.00 | 95.0 (1.5) |
| S2 | Distance splines | 200 | +2.35 (0.05) | 0.76 | 1.03 | 13.0 (2.4) |
| S2 | Reporting-domain FE | 200 | +0.11 (0.05) | 0.76 | 1.00 | 94.5 (1.6) |
| S2 | Gaussian BYM | 200 | +0.32 (0.05) | 0.75 | 0.99 | 93.0 (1.8) |
| S2 | No spatial term | 200 | +13.47 (0.05) | 0.70 | 1.15 | 0.0 (0.0) |
| S2 | Restricted spatial regression | 200 | +10.39 (0.05) | 0.71 | 0.97 | 0.0 (0.0) |
| S2 | Spatial DML | 20 | +0.11 (0.16) | 0.74 | 1.09 | 95.0 (4.9) |
| S2 | Thin-plate smooth ($k = 400$) | 200 | +0.32 (0.05) | 0.73 | 1.00 | 95.5 (1.5) |
| S2 | Spatial+ ($k = 400$) | 200 | +0.09 (0.05) | 0.76 | 1.00 | 96.5 (1.3) |

| Scen. | Estimator | Reps | Bias (MCSE) | Emp. SD | SE ratio | Coverage (MCSE) |
|---|---|---:|---|---:|---:|---|
| S2 | Upazila FE | 200 | +0.12 (0.05) | 0.75 | 0.98 | 95.0 (1.5) |
| S3 | Community FE | 200 | +0.02 (0.06) | 0.89 | 0.99 | 93.5 (1.7) |
| S3 | Distance splines | 200 | +6.29 (0.06) | 0.77 | 1.04 | 0.0 (0.0) |
| S3 | Reporting-domain FE | 200 | +4.29 (0.06) | 0.82 | 0.97 | 0.0 (0.0) |
| S3 | Gaussian BYM | 200 | +4.54 (0.06) | 0.82 | 0.96 | 0.0 (0.0) |
| S3 | No spatial term | 200 | +20.09 (0.06) | 0.70 | 1.20 | 0.0 (0.0) |
| S3 | Restricted spatial regression | 200 | +16.49 (0.06) | 0.74 | 0.94 | 0.0 (0.0) |
| S3 | Spatial DML | 20 | +2.95 (0.20) | 0.88 | 0.91 | 10.0 (6.7) |
| S3 | Thin-plate smooth ($k = 400$) | 200 | +2.94 (0.06) | 0.82 | 0.90 | 2.0 (1.0) |
| S3 | Spatial+ ($k = 400$) | 200 | +2.56 (0.06) | 0.84 | 0.91 | 10.0 (2.1) |
| S3 | Upazila FE | 200 | +2.36 (0.06) | 0.86 | 0.88 | 15.5 (2.6) |
| S4 | Community FE | 300 | −0.06 (0.05) | 0.89 | 0.98 | 94.7 (1.3) |
| S4 | Distance splines | 300 | +4.05 (0.09) | 1.54 | 0.54 | 4.7 (1.2) |
| S4 | Reporting-domain FE | 300 | +1.14 (0.05) | 0.89 | 0.90 | 66.7 (2.7) |
| S4 | Gaussian BYM | 300 | +1.36 (0.05) | 0.89 | 0.89 | 55.0 (2.9) |
| S4 | No spatial term | 300 | +10.08 (0.17) | 2.70 | 0.30 | 0.0 (0.0) |
| S4 | Restricted spatial regression | 300 | +8.37 (0.15) | 2.42 | 0.29 | 0.3 (0.3) |
| S4 | Spatial DML | 20 | +0.18 (0.20) | 0.93 | 0.88 | 95.0 (4.9) |
| S4 | Thin-plate smooth ($k = 400$) | 300 | +0.06 (0.04) | 0.75 | 0.98 | 95.0 (1.3) |
| S4 | Spatial+ ($k = 400$) | 300 | −0.06 (0.04) | 0.77 | 0.99 | 94.7 (1.3) |
| S4 | Upazila FE | 300 | +0.13 (0.05) | 0.82 | 0.92 | 93.3 (1.4) |
| S5 | Community FE | 300 | −0.02 (0.05) | 0.89 | 0.99 | 95.3 (1.2) |
| S5 | Distance splines | 300 | +4.46 (0.05) | 0.88 | 0.92 | 0.0 (0.0) |
| S5 | Reporting-domain FE | 300 | +3.08 (0.05) | 0.90 | 0.91 | 4.0 (1.1) |
| S5 | Gaussian BYM | 300 | +3.53 (0.05) | 0.90 | 0.89 | 1.7 (0.7) |
| S5 | No spatial term | 300 | +7.59 (0.06) | 0.93 | 0.84 | 0.0 (0.0) |
| S5 | Restricted spatial regression | 300 | +6.98 (0.06) | 0.94 | 0.77 | 0.0 (0.0) |
| S5 | Spatial DML | 20 | +1.57 (0.15) | 0.66 | 1.27 | 50.0 (11.2) |
| S5 | Thin-plate smooth ($k = 400$) | 300 | +1.80 (0.05) | 0.83 | 0.92 | 33.7 (2.7) |
| S5 | Spatial+ ($k = 400$) | 300 | +1.43 (0.05) | 0.83 | 0.94 | 50.7 (2.9) |
| S5 | Upazila FE | 300 | −0.07 (0.04) | 0.78 | 0.95 | 94.0 (1.4) |
| S6 | Community FE | 300 | −1.78 (0.05) | 0.93 | 0.96 | 45.3 (2.9) |
| S6 | Distance splines | 300 | +1.57 (0.04) | 0.76 | 1.05 | 47.3 (2.9) |
| S6 | Reporting-domain FE | 300 | +0.07 (0.04) | 0.78 | 1.01 | 95.7 (1.2) |
| S6 | Gaussian BYM | 300 | +0.30 (0.04) | 0.77 | 1.01 | 91.7 (1.6) |
| S6 | No spatial term | 300 | +13.39 (0.05) | 0.72 | 1.15 | 0.0 (0.0) |
| S6 | Restricted spatial regression | 300 | +10.26 (0.04) | 0.72 | 0.96 | 0.0 (0.0) |
| S6 | Thin-plate smooth ($k = 400$) | 300 | −0.84 (0.04) | 0.77 | 0.95 | 77.0 (2.4) |
| S6 | Spatial+ ($k = 400$) | 300 | −1.09 (0.04) | 0.80 | 0.95 | 67.7 (2.7) |
| S6 | Upazila FE | 300 | −0.96 (0.05) | 0.85 | 0.88 | 72.0 (2.6) |
| S7 | Community FE | 300 | +0.01 (0.05) | 0.88 | 1.00 | 94.3 (1.3) |
| S7 | Distance splines | 300 | +1.92 (0.04) | 0.75 | 1.06 | 25.7 (2.5) |
| S7 | Reporting-domain FE | 300 | +0.44 (0.04) | 0.79 | 1.00 | 92.7 (1.5) |
| S7 | Gaussian BYM | 300 | +0.66 (0.04) | 0.79 | 0.99 | 84.7 (2.1) |
| S7 | No spatial term | 300 | +13.27 (0.04) | 0.69 | 1.19 | 0.0 (0.0) |
| S7 | Restricted spatial regression | 300 | +10.13 (0.04) | 0.69 | 1.00 | 0.0 (0.0) |
| S7 | Thin-plate smooth ($k = 400$) | 300 | −0.37 (0.04) | 0.78 | 0.95 | 91.0 (1.7) |
| S7 | Spatial+ ($k = 400$) | 300 | −0.54 (0.04) | 0.80 | 0.95 | 88.7 (1.8) |
| S7 | Upazila FE | 300 | −0.22 (0.05) | 0.82 | 0.91 | 91.3 (1.6) |

Table S10: Sensitivity of the priority list to the spatial structure and the weights: number of domains with a model probability of at least 0.90 of being among the $K$ domains with the highest modelled prevalence of blood lead $\geq 5$ µg/dL. Queen contiguity: 157 edges (main analysis). Four-nearest-neighbour: symmetric graph between the mean locations of each domain's tested children, 164 edges. Independent: no spatial structure. Each fit uses 4,000 draws and re-estimates the variance and mixing parameters. Eight domains met the threshold for $K = 15$ in all twelve fits (Chandpur, Dhaka, Dhaka North City Corporation, Dhaka South City Corporation, Gazipur, Munshiganj, Narayanganj and Narsingdi). Brahmanbaria's probabilities under the supplied weight were 0.921, 0.903 and 0.845 (queen, four-nearest-neighbour, independent), and Kishoreganj's 0.888, 0.908 and 0.860.

| Weight | Spatial structure | $K = 10$ | $K = 15$ | $K = 20$ |
|---|---|---:|---:|---:|
| Supplied | Queen contiguity (main) | 7 | 9 | 14 |
| Supplied | 4-nearest-neighbour | 7 | 10 | 15 |
| Supplied | Independent effects | 7 | 8 | 13 |
| Response (A) | Queen contiguity (main) | 7 | 8 | 12 |
| Response (A) | 4-nearest-neighbour | 7 | 9 | 12 |
| Response (A) | Independent effects | 7 | 8 | 12 |
| Supplied × HH52B | Queen contiguity (main) | 7 | 9 | 13 |
| Supplied × HH52B | 4-nearest-neighbour | 7 | 9 | 14 |
| Supplied × HH52B | Independent effects | 7 | 8 | 12 |
| Response (A) × HH52B | Queen contiguity (main) | 7 | 8 | 12 |
| Response (A) × HH52B | 4-nearest-neighbour | 7 | 8 | 15 |
| Response (A) × HH52B | Independent effects | 7 | 8 | 12 |

Table S11: Same-sample comparison with Nasif (2026): coefficients on log blood lead per SD of the wealth score, expressed per household-population SD (our scale) and per unweighted SD among the 10,622 tested children (0.896), the scale on which our coefficients match Nasif's at their reported precision (Nasif does not state the SD used); design-based (strata and PSUs) and cluster-robust standard errors. “District” is the survey's district code HH7A, which has 67 values (the reporting domains). Within-cluster models use the children in non-singleton clusters.

| Model | $N$ | Per household SD | Per child SD | SE design | SE cluster | Nasif (SE) | Nasif $N$ |
|---|---:|---:|---:|---:|---:|---|---:|
| National | 10,622 | 0.1157 | 0.1006 | 0.0072 | 0.0082 | 0.101 (0.008) | 10,622 |
| Within district | 10,622 | −0.0206 | −0.0179 | 0.0070 | 0.0071 | −0.018 (0.007) | 10,622 |
| Within cluster | 10,241 | −0.0432 | −0.0376 | 0.0076 | 0.0077 | −0.038 (0.008) | 10,241 |

Table S12: Held-out validation of domain prevalence: leave-one-domain-out prediction of each domain's direct estimate (model refitted on the other 66 domains). Bounded: binomial sampling model with effective sample size $n/d$ ($d$ = median design effect, 1.33 at $\geq$5 and 1.02 at $\geq$10 µg/dL), used for both methods (main analysis). Earlier: Gaussian noise on the probability scale (distributional model) and logit-normal noise (smoother). (a) All 67 domains: CRPS (percentage points); central 90% predictive intervals covering the direct estimate, $n/67$ (%); mean (SD) of the randomised probability integral transform (PIT; 0.5 and 0.29 if calibrated); number of central 90% limits outside $[0, 1]$; RMSE of the predictive mean (pp). (b) The 14 domains with the highest direct prevalence at the same threshold: CRPS, covered $n/14$ and mean error (prediction minus direct, pp); for $\geq$10 µg/dL also the 14 domains highest at $\geq$5 µg/dL, for comparison. Subsets selected on the observed outcome favour negative errors (regression to the mean); these comparisons are descriptive.

(a) All domains

| Sampling model | Threshold | Method | CRPS | Covered (%) | PIT mean (SD) | Outside $[0, 1]$ | RMSE |
|---|---|---|---|---|---|---|---|
| Bounded (binomial) | $\geq$5 | Distributional | 4.13 | 60/67 (90) | 0.47 (0.27) | 0 | 7.01 |
| Bounded (binomial) | $\geq$5 | Direct smoother | 4.14 | 59/67 (88) | 0.48 (0.28) | 0 | 7.10 |
| Bounded (binomial) | $\geq$10 | Distributional | 1.99 | 56/67 (84) | 0.48 (0.31) | 0 | 4.95 |
| Bounded (binomial) | $\geq$10 | Direct smoother | 1.95 | 59/67 (88) | 0.44 (0.31) | 0 | 4.68 |
| Earlier | $\geq$5 | Distributional | 4.11 | 60/67 (90) | 0.47 (0.27) | 1 | 7.01 |
| Earlier | $\geq$5 | Direct smoother | 4.13 | 58/67 (87) | 0.48 (0.28) | 0 | 7.16 |
| Earlier | $\geq$10 | Distributional | 1.94 | 55/67 (82) | 0.44 (0.31) | 27 | 4.95 |
| Earlier | $\geq$10 | Direct smoother | 2.01 | 60/67 (90) | 0.44 (0.30) | 0 | 4.94 |

(b) Highest-prevalence fifth (14 domains)

| | | | Highest at the same threshold | | | Highest at $\geq$5 µg/dL | | |
|---|---|---|---|---|---|---|---|---|
| Sampling model | Threshold | Method | CRPS | Covered | Mean error | CRPS | Covered | Mean error |
| Bounded (binomial) | $\geq$5 | Distributional | 4.96 | 11/14 | −2.45 | same subset | | |
| Bounded (binomial) | $\geq$5 | Direct smoother | 5.18 | 11/14 | −2.94 | same subset | | |
| Bounded (binomial) | $\geq$10 | Distributional | 5.59 | 9/14 | −1.67 | 4.23 | 13/14 | +0.90 |
| Bounded (binomial) | $\geq$10 | Direct smoother | 5.03 | 11/14 | −2.09 | 4.06 | 13/14 | −0.25 |
| Earlier | $\geq$5 | Distributional | 4.91 | 12/14 | −2.45 | same subset | | |
| Earlier | $\geq$5 | Direct smoother | 5.12 | 11/14 | −3.13 | same subset | | |
| Earlier | $\geq$10 | Distributional | 5.37 | 11/14 | −1.67 | 4.21 | 13/14 | +0.90 |
| Earlier | $\geq$10 | Direct smoother | 5.02 | 13/14 | −1.77 | 4.09 | 13/14 | +0.06 |

Table S13: All 67 reporting domains, sorted by median simulated rank for blood lead ≥5 µg/dL (supplied weight, queen graph): number tested; direct prevalence (%); modelled prevalence of blood lead ≥5 µg/dL under the supplied weight (%, 95% model-draw interval), under response weight A (%, point estimate), and the response-minus-supplied difference in percentage points; modelled prevalence ≥10 µg/dL; median rank (90% interval); model probability of being in the top 15 under the supplied weight; bootstrap frequency (share of 200 survey-bootstrap replicates in the top 15, supplied weight; Monte Carlo SE about 0.021 at 0.90); model probability under response weight A; expected share of national children ≥5 µg/dL (burden, %) and burden rank.

| Domain | $n$ | Direct | Model (95% interval) | Resp. A | Diff. | ≥10 | Rank (90%) | P(top 15) | Boot. freq. | P(top 15), resp. A | Burden | Burden rank |
|---|---|---|---|---|---|---|---|---|---|---|---|---|
| Dhaka South City Corporation | 81 | 90.1 | 93.9 (88.5, 97.4) | 93.9 | 0.0 | 51.9 | 1 (1–3) | 1.00 | 1.00 | 1.00 | 4.0 | 8 |
| Narayanganj | 119 | 93.7 | 91.7 (87.7, 95.0) | 92.2 | +0.4 | 28.2 | 2 (1–4) | 1.00 | 1.00 | 1.00 | 5.1 | 3 |
| Dhaka North City Corporation | 126 | 92.1 | 90.8 (85.0, 95.0) | 90.0 | −0.8 | 33.8 | 3 (1–4) | 1.00 | 1.00 | 1.00 | 6.1 | 1 |
| Dhaka | 94 | 89.6 | 87.7 (81.8, 92.8) | 87.5 | −0.1 | 27.6 | 4 (2–4) | 1.00 | 1.00 | 1.00 | 4.7 | 5 |
| Munshiganj | 106 | 65.7 | 70.3 (60.8, 78.8) | 70.4 | +0.1 | 14.8 | 5 (5–7) | 1.00 | 1.00 | 1.00 | 1.6 | 21 |
| Gazipur | 153 | 65.7 | 69.4 (62.7, 75.7) | 69.0 | −0.4 | 11.4 | 6 (5–7) | 1.00 | 1.00 | 1.00 | 5.7 | 2 |
| Narsingdi | 117 | 63.8 | 65.9 (55.9, 74.9) | 65.4 | −0.6 | 11.2 | 7 (5–8) | 1.00 | 1.00 | 1.00 | 2.8 | 12 |
| Chandpur | 180 | 53.9 | 55.3 (48.2, 62.8) | 55.5 | +0.2 | 5.7 | 9 (8–13) | 0.99 | 1.00 | 0.99 | 3.0 | 11 |
| Brahmanbaria | 165 | 50.6 | 52.9 (44.8, 61.9) | 50.9 | −2.0 | 8.6 | 10 (8–17) | 0.92 | 0.92 | 0.84 | 3.4 | 9 |
| Kishoreganj | 124 | 52.9 | 52.3 (43.8, 61.5) | 51.8 | −0.5 | 5.8 | 11 (8–18) | 0.89 | 0.94 | 0.87 | 3.0 | 11 |
| Chattogram City Corporation | 107 | 52.3 | 51.4 (37.7, 64.9) | 47.5 | −3.9 | 8.4 | 12 (8–23) | 0.75 | 0.77 | 0.55 | 2.6 | 14 |
| Habiganj | 227 | 48.0 | 49.7 (42.5, 57.0) | 49.4 | −0.4 | 6.2 | 13 (9–19) | 0.78 | 0.79 | 0.76 | 2.0 | 18 |
| Moulvibazar | 149 | 47.4 | 49.1 (39.6, 58.7) | 47.9 | −1.2 | 6.6 | 13 (9–22) | 0.67 | 0.72 | 0.60 | 1.4 | 24 |
| Manikganj | 98 | 46.7 | 49.1 (38.5, 59.8) | 50.5 | +1.4 | 8.4 | 14 (8–22) | 0.65 | 0.64 | 0.76 | 1.1 | 28 |
| Sunamganj | 197 | 50.4 | 46.7 (39.0, 53.3) | 45.7 | −1.0 | 5.0 | 16 (11–22) | 0.46 | 0.53 | 0.38 | 2.0 | 18 |
| Sylhet | 106 | 43.4 | 46.8 (36.7, 57.1) | 46.1 | −0.7 | 5.5 | 16 (9–25) | 0.48 | 0.44 | 0.45 | 2.4 | 15 |
| Chattogram | 172 | 45.4 | 45.1 (37.6, 52.4) | 45.7 | +0.6 | 8.0 | 18 (12–24) | 0.29 | 0.33 | 0.39 | 4.1 | 7 |
| Khagrachhari | 128 | 40.5 | 44.3 (35.1, 53.5) | 44.0 | −0.3 | 5.9 | 18 (11–26) | 0.27 | 0.24 | 0.29 | 0.4 | 49 |
| Tangail | 94 | 46.5 | 45.0 (35.6, 54.0) | 46.1 | +1.1 | 6.5 | 18 (11–26) | 0.34 | 0.27 | 0.45 | 2.4 | 15 |
| Cumilla | 141 | 44.7 | 42.5 (34.5, 49.9) | 41.8 | −0.6 | 3.8 | 20 (14–27) | 0.13 | 0.10 | 0.11 | 4.8 | 5 |
| Mymensingh | 162 | 39.0 | 41.9 (33.3, 50.6) | 43.0 | +1.1 | 5.0 | 21 (13–28) | 0.12 | 0.12 | 0.18 | 4.5 | 6 |
| Shariatpur | 135 | 46.4 | 42.1 (33.4, 50.8) | 41.9 | −0.1 | 5.2 | 21 (13–28) | 0.13 | 0.09 | 0.14 | 1.0 | 31 |
| Barishal | 175 | 39.6 | 39.9 (33.1, 47.2) | 40.0 | +0.1 | 4.9 | 23 (17–29) | 0.03 | 0.03 | 0.03 | 1.4 | 24 |
| Faridpur | 128 | 37.3 | 40.0 (32.0, 48.2) | 40.6 | +0.5 | 5.1 | 23 (15–29) | 0.05 | 0.06 | 0.07 | 1.4 | 24 |
| Madaripur | 136 | 42.1 | 39.3 (31.5, 48.0) | 40.2 | +0.9 | 3.9 | 24 (16–30) | 0.04 | 0.04 | 0.08 | 0.8 | 38 |
| Rangamati | 114 | 36.6 | 37.5 (28.0, 48.1) | 38.2 | +0.7 | 6.1 | 25 (16–33) | 0.04 | 0.04 | 0.05 | 0.2 | 62 |
| Lakshmipur | 152 | 33.8 | 35.2 (27.9, 43.2) | 34.9 | −0.3 | 3.4 | 28 (21–33) | 0.00 | 0.00 | 0.00 | 1.6 | 22 |
| Noakhali | 275 | 36.3 | 34.6 (29.0, 40.4) | 34.8 | +0.3 | 2.5 | 28 (23–33) | 0.00 | 0.00 | 0.00 | 2.6 | 14 |
| Khulna | 133 | 37.6 | 34.6 (27.2, 42.6) | 35.0 | +0.4 | 3.1 | 28 (22–34) | 0.00 | 0.00 | 0.00 | 1.3 | 25 |
| Cox’s Bazar | 213 | 30.0 | 34.5 (27.8, 41.5) | 36.4 | +1.9 | 5.7 | 28 (22–34) | 0.00 | 0.00 | 0.00 | 2.1 | 17 |
| Gopalganj | 120 | 26.3 | 29.5 (22.2, 37.0) | 29.4 | −0.1 | 3.7 | 33 (27–42) | 0.00 | 0.00 | 0.00 | 0.6 | 41 |
| Bandarban | 271 | 29.7 | 29.3 (22.8, 36.5) | 30.2 | +0.9 | 3.1 | 33 (28–41) | 0.00 | 0.00 | 0.00 | 0.2 | 63 |
| Bhola | 203 | 27.0 | 28.3 (22.9, 33.7) | 28.8 | +0.5 | 2.9 | 34 (30–41) | 0.00 | 0.00 | 0.00 | 1.0 | 31 |
| Netrakona | 157 | 31.5 | 29.1 (22.7, 35.8) | 28.0 | −1.0 | 2.7 | 34 (28–41) | 0.00 | 0.00 | 0.00 | 1.0 | 31 |
| Bogura | 135 | 27.8 | 27.9 (21.2, 35.1) | 28.9 | +1.0 | 3.5 | 35 (29–44) | 0.00 | 0.00 | 0.00 | 1.5 | 22 |
| Feni | 202 | 28.4 | 28.2 (22.7, 33.9) | 29.2 | +0.9 | 2.2 | 35 (30–42) | 0.00 | 0.00 | 0.00 | 0.9 | 34 |
| Barguna | 191 | 32.7 | 27.2 (21.2, 33.4) | 27.3 | +0.1 | 2.8 | 36 (30–44) | 0.00 | 0.00 | 0.00 | 0.4 | 52 |
| Joypurhat | 112 | 27.8 | 24.7 (17.8, 31.4) | 26.1 | +1.3 | 2.4 | 39 (32–50) | 0.00 | 0.00 | 0.00 | 0.3 | 57 |
| Pirojpur | 176 | 23.4 | 24.2 (16.6, 31.5) | 24.1 | −0.1 | 2.6 | 40 (32–52) | 0.00 | 0.00 | 0.00 | 0.4 | 49 |
| Jhalokati | 168 | 18.6 | 23.8 (16.8, 30.2) | 23.2 | −0.6 | 2.1 | 41 (33–52) | 0.00 | 0.00 | 0.00 | 0.2 | 64 |
| Kurigram | 198 | 24.3 | 22.6 (16.9, 28.3) | 22.5 | −0.1 | 3.2 | 43 (35–52) | 0.00 | 0.00 | 0.00 | 0.9 | 35 |
| Satkhira | 147 | 24.4 | 22.5 (15.9, 29.6) | 21.9 | −0.6 | 2.0 | 44 (35–54) | 0.00 | 0.00 | 0.00 | 0.7 | 38 |
| Patuakhali | 175 | 22.0 | 22.1 (17.5, 26.5) | 22.1 | 0.0 | 1.3 | 44 (38–51) | 0.00 | 0.00 | 0.00 | 0.5 | 47 |
| Bagerhat | 132 | 21.5 | 21.9 (15.9, 28.4) | 21.6 | −0.2 | 1.8 | 45 (36–54) | 0.00 | 0.00 | 0.00 | 0.5 | 46 |
| Nilphamari | 213 | 25.1 | 21.3 (16.2, 26.3) | 21.3 | −0.1 | 2.0 | 46 (38–54) | 0.00 | 0.00 | 0.00 | 0.8 | 38 |
| Narail | 196 | 20.1 | 21.1 (15.8, 26.8) | 21.4 | +0.3 | 1.5 | 46 (38–54) | 0.00 | 0.00 | 0.00 | 0.3 | 59 |
| Rajbari | 159 | 22.7 | 20.7 (15.1, 26.8) | 21.6 | +0.9 | 1.5 | 47 (38–55) | 0.00 | 0.00 | 0.00 | 0.4 | 53 |
| Rangpur | 179 | 21.9 | 20.5 (15.4, 25.8) | 20.9 | +0.4 | 1.7 | 47 (39–55) | 0.00 | 0.00 | 0.00 | 1.0 | 31 |
| Sherpur | 158 | 19.8 | 20.0 (14.2, 26.1) | 19.5 | −0.5 | 1.7 | 48 (39–56) | 0.00 | 0.00 | 0.00 | 0.5 | 47 |
| Gaibandha | 169 | 20.8 | 20.2 (13.5, 27.0) | 20.0 | −0.1 | 2.4 | 48 (37–57) | 0.00 | 0.00 | 0.00 | 0.7 | 39 |
| Jamalpur | 181 | 17.9 | 19.9 (14.0, 26.0) | 19.8 | −0.1 | 1.9 | 49 (39–57) | 0.00 | 0.00 | 0.00 | 1.0 | 31 |
| Sirajganj | 112 | 18.4 | 19.9 (13.5, 26.7) | 19.9 | 0.0 | 2.0 | 49 (38–57) | 0.00 | 0.00 | 0.00 | 1.0 | 31 |

| Domain | $n$ | Direct | Model (95% interval) | Resp. A | Diff. | ≥10 | Rank (90%) | P(top 15) | Boot. freq. | P(top 15), resp. A | Burden | Burden rank |
|---|---|---|---|---|---|---|---|---|---|---|---|---|
| Dinajpur | 159 | 16.6 | 17.8 (12.3, 23.7) | 17.8 | −0.1 | 1.8 | 52 (42–59) | 0.00 | 0.00 | 0.00 | 0.9 | 33 |
| Lalmonirhat | 213 | 18.0 | 16.4 (11.9, 21.6) | 16.4 | 0.0 | 1.8 | 54 (47–60) | 0.00 | 0.00 | 0.00 | 0.4 | 51 |
| Naogaon | 112 | 14.2 | 16.1 (11.1, 22.0) | 17.2 | +1.1 | 1.5 | 55 (47–61) | 0.00 | 0.00 | 0.00 | 0.5 | 45 |
| Pabna | 159 | 15.8 | 15.4 (9.4, 22.8) | 15.6 | +0.2 | 1.8 | 56 (46–63) | 0.00 | 0.00 | 0.00 | 0.6 | 41 |
| Thakurgaon | 188 | 15.0 | 15.7 (11.2, 21.4) | 15.6 | −0.2 | 1.2 | 56 (48–61) | 0.00 | 0.00 | 0.00 | 0.4 | 54 |
| Jhenaidah | 182 | 20.1 | 14.8 (10.8, 19.8) | 15.2 | +0.4 | 1.2 | 57 (51–62) | 0.00 | 0.00 | 0.00 | 0.5 | 48 |
| Panchagarh | 205 | 11.3 | 13.5 (8.8, 19.2) | 13.6 | +0.1 | 1.5 | 59 (52–64) | 0.00 | 0.00 | 0.00 | 0.3 | 61 |
| Jashore | 156 | 12.1 | 12.4 (8.7, 17.1) | 12.5 | 0.0 | 0.9 | 60 (54–65) | 0.00 | 0.00 | 0.00 | 0.6 | 43 |
| Magura | 211 | 10.7 | 11.6 (8.3, 15.5) | 11.6 | +0.1 | 0.9 | 61 (57–65) | 0.00 | 0.00 | 0.00 | 0.2 | 65 |
| Chapainababganj | 200 | 7.9 | 10.9 (7.2, 15.0) | 11.0 | +0.1 | 1.3 | 62 (58–66) | 0.00 | 0.00 | 0.00 | 0.3 | 56 |
| Kushtia | 147 | 5.9 | 9.6 (6.0, 13.3) | 9.5 | −0.1 | 0.9 | 64 (59–66) | 0.00 | 0.00 | 0.00 | 0.3 | 57 |
| Chuadanga | 178 | 7.1 | 9.9 (5.7, 14.6) | 10.0 | +0.1 | 1.0 | 64 (58–66) | 0.00 | 0.00 | 0.00 | 0.2 | 64 |
| Natore | 142 | 5.0 | 10.1 (6.8, 13.8) | 10.1 | +0.1 | 0.6 | 64 (59–66) | 0.00 | 0.00 | 0.00 | 0.3 | 60 |
| Rajshahi | 176 | 7.7 | 10.0 (6.8, 13.3) | 10.5 | +0.5 | 0.6 | 64 (59–66) | 0.00 | 0.00 | 0.00 | 0.4 | 51 |
| Meherpur | 133 | 6.7 | 5.2 (3.3, 7.9) | 5.3 | +0.1 | 0.5 | 67 (66–67) | 0.00 | 0.00 | 0.00 | 0.0 | 67 |

Table S14: STROBE checklist for cross-sectional studies (von Elm et al., 2007): where each item is reported.

| Item | Recommendation | Where reported |
|---|---|---|
| 1 | Title and abstract: design and a balanced summary | Title; Abstract (cross-sectional secondary analysis) |
| 2 | Background and rationale | Introduction, paragraphs 1–4 (same-survey studies benchmarked) |
| 3 | Objectives | Introduction, final paragraph |
| 4 | Study design | Methods, “Survey, participants and blood sampling” (cross-sectional secondary analysis) |
| 5 | Setting, dates, locations | Methods (fieldwork 24 February–30 June 2025; 131 strata, 3,149 PSUs) |
| 6 | Participants: eligibility and selection | Methods; Figure 1 (roster, UF8A, LT27, C_labresult, sentinel 999) |
| 7 | Variables: outcomes, exposures, confounders, effect modifiers | Methods, “Outcome, exposure and covariates” and “Estimands”; Supplementary Methods; variable dictionary |
| 8 | Data sources and measurement | Methods (venous blood; laboratory method not documented by the survey report; soil by XRF); Supplementary Methods |
| 9 | Bias | Methods (non-response, coordinates, fieldwork checks); Discussion, limitations; Tables S3 and S7 |
| 10 | Study size | Figure 1; Table 1 (denominator of every model) |
| 11 | Quantitative variables | Methods (log scale; wealth standardisation; age categories; education codings) |
| 12 | Statistical methods, missing data, design, sensitivity analyses | Methods, all subsections (variance frames: “Variance estimation and interval types”); Supplementary Methods |
| 13 | Participants at each stage, reasons for non-participation, flow diagram | Methods; Figure 1; Table S1 |
| 14 | Descriptive data and missing data per variable | Table S1 (characteristics of selected, collected and valid children, with weighted percentages); missing data per variable in Methods and Supplementary Methods |
| 15 | Outcome data | Results, “Official estimates and the same-survey benchmark” |
| 16 | Main results: unadjusted and adjusted estimates with precision | Results, “The wealth association across geographic scales” (unadjusted national estimate, then age- and sex-adjusted and fixed-effects estimates with 95% CIs); Table 1; Figure 2 |
| 17 | Other analyses: subgroups, interactions, sensitivity | Results, “Sensitivity analyses”; Tables S3–S7 and S10–S13 |
| 18 | Key results | Discussion, “Principal findings” |
| 19 | Limitations | Discussion, “Strengths and limitations” |
| 20 | Interpretation | Discussion |
| 21 | Generalisability | Discussion (single survey; reproduction within, not replication across, populations) |
| 22 | Funding | Funding statement of the full version; during double-anonymous review, the submission system |

Table S15: Automated checks of displays and decisions (`tools/manuscript_numbers.py verify`): plotted counts, values and intervals against the code outputs (Figure 4 direct intervals recomputed as direct $\pm 1.96$ SE), threshold counts recomputed from the draw-level summaries, upper-tail sets rebuilt by re-ranking the direct prevalences, rendered font sizes and the order of supplementary citations in the main text. The last rows are negative controls: altered copies that `verify` must reject. The command exits with an error if any check fails or any control is accepted.

| Check | Detail | Result |
|---|---|---|
| Figure 1 node counts equal sample_flow.csv | 10 nodes | pass |
| Figure 1 flow is arithmetically closed | selected - not collected = collected, etc. | pass |
| Figure 2 plotted estimates and intervals equal the model outputs | 18 intervals, max \|diff\| 0.0e+00 | pass |
| Figure 4 data and targeting table have one row per domain | 25 plotted rows, 25 targeting rows | pass |
| Figure 4 shows the 25 domains with the lowest median rank | order and membership | pass |
| Figure 4 plotted prevalences, rank intervals and model probabilities equal p3_11d | max \|diff\| 0.0e+00 | pass |
| Figure 4 bootstrap frequencies equal p3_11g | top 15, supplied weight | pass |
| Figure 4 direct-estimate intervals match both endpoints (direct +/- 1.96 SE, finite, by domain) | 25 domains; 0 non-finite endpoint rows; max \|diff\| 0.0e+00 | pass |
| P(top 10) >= 0.90 count, blood weight (chblweight) | 7 | pass |
| P(top 15) >= 0.90 count, blood weight (chblweight) | 9 | pass |
| P(top 20) >= 0.90 count, blood weight (chblweight) | 14 | pass |
| P(top 10) >= 0.90 count, response weight (model A) | 7 | pass |
| P(top 15) >= 0.90 count, response weight (model A) | 8 | pass |
| P(top 20) >= 0.90 count, response weight (model A) | 12 | pass |
| P(top 10) >= 0.90 count, blood weight x eligible children | 7 | pass |
| P(top 15) >= 0.90 count, blood weight x eligible children | 9 | pass |
| P(top 20) >= 0.90 count, blood weight x eligible children | 13 | pass |

| Check | Detail | Result |
|---|---|---|
| P(top 10) >= 0.90 count, response weight x eligible children | 7 | pass |
| P(top 15) >= 0.90 count, response weight x eligible children | 8 | pass |
| P(top 20) >= 0.90 count, response weight x eligible children | 12 | pass |
| bootstrap frequency >= 0.90 count (top 15), blood weight (chblweight) | 10 | pass |
| bootstrap frequency >= 0.90 count (top 15), response weight (model A) | 9 | pass |
| core under every weight and graph equals summary_11 | 8 | pass |
| main targeting table equals the queen / supplied-weight fit of the graph sensitivity | P(top 15) | pass |
| domain roster has one row per domain | 67 domains | pass |
| upper tail at e5: flagged domains equal the 14 highest direct prevalences at e5 | 14 flagged, 14 in the re-ranked set | pass |
| upper tail at e5: every row agrees | 402 rows in 6 fits; 0 disagree; roster complete: True | pass |
| upper tail at e10: flagged domains equal the 14 highest direct prevalences at e10 | 14 flagged, 14 in the re-ranked set | pass |
| upper tail at e10: every row agrees | 402 rows in 6 fits; 0 disagree; roster complete: True | pass |
| subset labelled as defined at >=5 equals the 14 highest direct prevalences at >=5 | 14 domains | pass |
| official table: supplied weight matches every audited cell | 224 of 224 (x HH52B: 38) | pass |
| core domains named in the Discussion equal the computed core | Chandpur, Dhaka, Dhaka North City Corporation, Dhaka South City Corporation, Gazipur, Muns | pass |
| Figure 5 mapped prevalence and top-15 probability equal p3_11d for all 67 domains | 67 domains, max \|diff\| 0.0e+00 | pass |
| Figure 5 outlines exactly the domains with probability >= 0.90 in all twelve fits | 8 outlined, 8 in the twelve-fit core | pass |
| main figures: smallest printed text >= 6.3 pt at the IOP text width (153 mm) | fig1_flow 6.97, fig2_wealth_by_scale 7.22, fig3_shift_not_tail 8.07, fig4_domain_ | pass |
| main text cites Supplementary Tables in numerical order | [1, 2, 3, 4, 5, 6, 7, 8, 9, 10, 11, 12, 13, 14, 15, 16] | pass |
| main text cites Supplementary Figures in numerical order | [1, 2, 3, 4] | pass |
| negative control: >=5-defined top 14 substituted for the >=10 set is rejected | upper tail at e10: flagged domains equal the 14 highest direct prevalences at e10; upper t | pass |
| negative control: one plotted direct SE doubled in Figure 4 is rejected | Figure 4 direct-estimate intervals match both endpoints (direct +/- 1.96 SE, finite, by do | pass |
| negative control: Narayanganj plotted direct SE blanked in Figure 4 is rejected | Figure 4 direct-estimate intervals match both endpoints (direct +/- 1.96 SE, finite, by do | pass |
| negative control: one true >=10 flag (domain 12, legacy distributional fit) cleared is rejected | upper tail at e10: every row agrees | pass |
| negative control: 10,622 changed to 10,621 in the abstract of main.tex is rejected | 1 mismatch: n_valid in Abstract | pass |

Table S16: Verification audit, summarised by section: for each section, figure or table caption of the main text (Main) and this supplement (Supplement), the number of tagged values in the generated LaTeX sources, the number that matched the formatted analysis output, and the number of distinct output files they were read from (`tools/manuscript_numbers.py verify`). The full ledger, one row per tagged value with its key, printed form, source file and result, is `outputs/manuscript/verification_audit.csv` in the code-only release. Numbers quoted from other sources, caption wording and definitions are outside this check.

| File | Section | Tagged | Matched | Files |
|---|---|---:|---:|---:|
| Main | Abstract | 17 | 17 | 9 |
| Main | Survey, participants and blood sampling | 29 | 29 | 6 |
| Main | Weights and denominators | 14 | 14 | 7 |
| Main | Outcome, exposure and covariates | 2 | 2 | 1 |
| Main | Estimands and nested geographic scales | 1 | 1 | 1 |
| Main | Spatial comparators | 2 | 2 | 1 |
| Main | Variance estimation and interval types | 12 | 12 | 5 |
| Main | Non-response | 24 | 24 | 4 |
| Main | Fieldwork and coordinate checks | 3 | 3 | 1 |
| Main | Simulation | 9 | 9 | 4 |
| Main | Domain distributions and priorities | 12 | 12 | 4 |
| Main | Software, verification and use of generative AI | 2 | 2 | 1 |
| Main | Official estimates and the same-survey benchmark | 18 | 18 | 6 |
| Main | How variation is distributed across scales | 12 | 12 | 3 |
| Main | The wealth association across geographic scales | 34 | 34 | 8 |
| Main | Sensitivity analyses | 37 | 37 | 11 |
| Main | Domain distributions: a shift, not a tail | 8 | 8 | 2 |
| Main | Domain priorities and their uncertainty | 71 | 71 | 8 |

| File | Section | Tagged | Matched | Files |
| --- | --- | ---: | ---: | ---: |
| Main | How much does geographic resolution change the wealth association? | 11 | 11 | 3 |
| Main | What the place contrast represents | 5 | 5 | 2 |
| Main | What a priority list can support | 4 | 4 | 3 |
| Main | Strengths and limitations | 2 | 2 | 2 |
| Main | Conclusions | 4 | 4 | 2 |
| Main | Supplementary data | 5 | 5 | 1 |
| Main | Figure 1 caption | 4 | 4 | 2 |
| Main | Figure 2 caption | 1 | 1 | 1 |
| Main | Figure 4 caption | 2 | 2 | 1 |
| Main | Figure 5 caption | 2 | 2 | 2 |
| Supplement | Variables and denominators. | 13 | 13 | 4 |
| Supplement | Official table reconciliation. | 5 | 5 | 2 |
| Supplement | Variance frames and interval types. | 4 | 4 | 3 |
| Supplement | Fieldwork and measurement checks. | 3 | 3 | 1 |
| Supplement | Coordinates. | 5 | 5 | 3 |
| Supplement | Basis rank. | 4 | 4 | 1 |
| Supplement | Restricted spatial regression, Gaussian BYM model and spatial double m | 12 | 12 | 4 |
| Supplement | Simulation design (ADEMP). | 10 | 10 | 3 |
| Supplement | Simulation results. | 31 | 31 | 4 |
| Supplement | Domain models. | 2 | 2 | 1 |
| Supplement | Prevalence validation. | 21 | 21 | 4 |
| Supplement | Survey bootstrap of the targeting procedure. | 11 | 11 | 3 |
| Supplement | Figure S2 caption | 3 | 3 | 1 |
| Supplement | Figure S3 caption | 2 | 2 | 2 |
| Supplement | Table S2 caption | 3 | 3 | 1 |
| Supplement | Table S6 caption | 1 | 1 | 1 |
| Supplement | Table S7 caption | 1 | 1 | 1 |
| Supplement | Table S9 caption | 1 | 1 | 2 |
| Supplement | Table S10 caption | 10 | 10 | 2 |
| Supplement | Table S11 caption | 2 | 2 | 2 |
| Supplement | Table S12 caption | 2 | 2 | 1 |
| Supplement | Table S13 caption | 2 | 2 | 1 |
| Supplement | Table S14 caption | 1 | 1 | 1 |
| Main | all sections | 347 | 347 | |
| Supplement | all sections | 149 | 149 | |
